# UPFinder-beta, a large language model to automatically classify food processing levels and identify ultra-processed foods in NHANES according to the Nova framework: a cross-sectional validation study

**DOI:** 10.64898/2026.12.07.26369905

**Authors:** Guanghao Qi, Casey M. Rebholz, Hyunju Kim

## Abstract

**Background:** The Nova framework is widely used to assign foods by processing levels. However, classification of foods is labor-intensive and time-consuming. Large language models (LLMs) might help expedite classification.

**Objectives:** In a cross-sectional validation study, we developed and evaluated UPFinder-beta (‘UPFinder’), a LLM-based program that automatically determines processing levels, and 18 subgroups within ultra-processed foods (UPF) in 24-hour dietary recalls in the National Health and Nutrition Examination Survey (NHANES).

**Methods:** All foods reported in two NHANES cycles (2013-2014; 2021-2023) were manually classified according to Nova. Llama-3.2-1B model was used as the base model and fine-tuned using these two cycles individually and combined. We calculated in-cycle (e.g., 80%/20% of training and test data sets in 2013-2014 cycle) and cross-cycle (e.g., trained in 2013-2014, and tested in 2021-2023) prediction accuracies. We used UPFinder to automatically assign Nova categories in the two cycles in between (2015-2016, 2017-2020). We evaluated the associations between per 10% higher energy from UPF and five prevalent cardiometabolic conditions using logistic regression in the four pooled cycles (2013 to 2023) and in the two manually-labeled cycles (2013-2014; 2021-2023).

**Results:** Relative to manual classification, UPFinder’s overall accuracy in assigning Nova categories ranged from 94.4 to 97.9% across in-cycle and cross-cycle prediction. In-cycle and cross-cycle accuracy for UPF was excellent (range: 91.5 to 96.2%). Each 10% higher energy from UPF was associated with greater odds of obesity, metabolic syndrome, hypertension, diabetes, but not chronic kidney disease in the four pooled cycles and in the two manually-labeled cycles at the false discovery rate <0.05. We identified 13 UPF subgroup-disease associations in the four pooled cycles, of which six were associated with obesity. Only one UPF subgroup-disease association was identified in the two manually-labeled cycles.

**Conclusions:** UPFinder is a powerful approach that determines processing levels in 24-hour dietary recalls. UPFinder may accelerate numerous research efforts involving UPF.

## INTRODUCTION

In the US, ultra-processed foods (UPF) account for nearly 60% of total energy intake (1). In research settings, the Nova framework has been used to determine the degree of food processing (2,3). Prospective cohort studies consistently reported that UPF consumption is associated with a greater risk of chronic conditions (3–5).

Despite the wide use of the Nova framework, the Nova system is descriptive in nature (2,3,6). Trained personnel with knowledge in nutrition need to manually read thousands of food descriptions to determine an appropriate Nova category. This process is labor-intensive and time-consuming, resulting in varying degree of consistency. Prior studies reported that the consistency of assignment of the Nova classification varies among food and nutrition specialists (7,8). Additionally, in an environment where new products are produced and product formulations change rapidly, such manual, expert-centered approach slows research on UPF, limits monitoring of UPF, and delays the ability to inform dietary recommendations.

Advances in deep neural networks have brought transformative changes to artificial intelligence (AI). Large language models (LLMs) now demonstrate strong performance in natural language generation and classification (9). Notable examples include ChatGPT (9) and Claude, frontier proprietary models, alongside open-source alternatives such as Llama (10,11), GLM (12) and Qwen (13). LLMs offer flexibility in analyzing unstructured text and assist in its interpretation. These capabilities can be leveraged to automatically determine the degree of food processing, substantially reducing manual human classification.

However, only few studies used LLM in nutrition research. One study developed FoodProX, a random forest classifier that predicts a food’s degree of processing from its nutrient content (14). Another study used a basic language model to automate classification of 13,000 foods by processing levels in a Canadian branded food product database (15). Another study asked the chat function in ChatGPT and DeepSeek to classify 1,168 foods in the Brazilian food composition table (16). Although these studies are promising, they have key limitations. First, UPF are not solely defined based on nutrient content, but rather defined based on the purpose and extent of food processing (3). A classifier that relies on nutrient content may have limited applicability for Nova compared to LLM-based methods. Second, a major question relevant for the studies of diet and health is whether a LLM-based approach can expedite classification of foods in validated dietary instruments such as 24-hour dietary recalls, not food composition tables. Third, dietary data collected from most federally funded cohort studies cannot be uploaded to ChatGPT due to data governance restrictions, severely limiting their utility in biomedical research.

We developed and evaluated an open-source classifier which automatically classifies foods and beverages according to Nova and 18 subgroups within UPF in 24-hour dietary recalls in the National Health and Nutrition Examination Survey (NHANES). We hypothesized that UPFinder-beta version (referred to as ‘UPFinder’ henceforth) would accurately classify foods based on Nova, and UPF consumption calculated from LLM-predicted data would be associated with poorer nutritional profile (17–20) and adverse cardiometabolic outcomes [obesity, hypertension, diabetes, chronic kidney disease (CKD), metabolic syndrome].

## METHODS

### Study Design and Study Population

We used data from four recent cycles of the National Health and Nutrition Examination Survey (NHANES, 2013-2014, 2015-2016, 2017-March 2020, 2021-2023), a repeated cross-sectional survey conducted every two years to assess health and nutritional status of the non-institutionalized civilian US population (21). NHANES uses a complex, multi-stage, stratified, clustered sampling design and provides nationally representative estimates (21). Participants complete one or two 24-hour dietary recalls and questionnaires on sociodemographic characteristics, health behaviors, and clinical characteristics, provide biospecimens for laboratory analyses, and undergo physical examinations. Participants provided an informed consent, and the study protocol was approved by the National Center for Health Statistics (NCHS) Research Ethics Review Board. Authors did not have access to information that could identify individual participants during or after data collection.

Participants with a complete 24-hour first day dietary recall were eligible for our study. Completed 24-hour dietary recalls were used for model training and development. For the analyses on nutritional characteristics of diets high in UPF, we excluded those missing key participant characteristics, such as age, sex, race, the ratio of family income to poverty, and body mass index (N=7,441 for 2013-2014, N=7,117 for 2015-2016, N=10,262 for 2017-March 2020, N=5,729 for 2021-2023). Data collection was interrupted during the 2019-2020 cycle due to COVID-19, thus the combined 2017-March 2020 data were released incorporating partially collected 2019-2020 data following the NCHS analytic guidance (22). Sample size for the 2021-2023 cycle was smaller due to the COVID-19 pandemic, with lower response rates (23). For the analyses of LLM-determined UPF exposure and cardiometabolic outcomes, our analyses focused only on adults aged ≥20 years (N=4,653 for 2013-2014, N=4,492 for 2015-2016, N=6,655 for 2017-March 2020, N=4,198 for 2021-2023) (**Supplemental Figure 1**).

### Manual classification according to food processing levels

In all cycles, trained interviewers administered a validated US Department of Agriculture (USDA) Automated Multiple-Pass Method (AMPM) at the mobile examination center (24,25). To minimize contact, in the 2021-2023, all dietary recalls were conducted via telephone (23). Participants reported foods and beverages they consumed over the preceding 24-hour period. For participants less than 6 years of age, interviews were conducted with a proxy. For children who were 6-<12 year of age, interviews were conducted with the child and the proxy. For participants who were >12 years of age, they reported their own dietary intake.

Two trained researchers divided the foods and beverages reported in the first day of the 24-hour dietary recall in the 2013-2014 and 2021-2021 cycles between them and each assigned a Nova category. Details on the classification system, and the procedure we used to assign the Nova categories has been published (26,27), which we followed the steps outlined in Martinez Steele et al (17,28). Briefly, the Nova classification system has 4 processing categories (2,3,6): 1) unprocessed or minimally processed foods, 2) processed culinary ingredients, 3) processed foods, and 4) UPF. Unprocessed or minimally processed foods include plant or animal foods that have undergone none or minimal processing (removing inedible parts, freezing, drying, fermenting, boiling, pasteurizing). Processed culinary ingredients include ingredients and spices that are often used in home cooking such as salt, pepper, or herbs. Processed foods represent a combination of the first and the second category, including canned vegetables, canned fruits, canned fish. UPF represents foods that contain little unprocessed or minimally processed foods, and have ingredients that are not used in everyday kitchens. To classify foods and beverages into an appropriate category, we used descriptive information (“main food description,” “additional food description,” “source of food,” and “combination food type”’ variables) from the corresponding Food and Nutrient Database for Dietary Studies (FNDDS) release (26,27). We reported examples of each of these food groups previously (26,27). To ensure high quality data, a third researcher independently coded a random 20% of all food items reported in these cycles. We found excellent agreement with the original coding (Cohen’s κ = 0.88). For the items that were coded differently, we assigned a lesser processing category (for example, processed foods instead of UPF) to be conservative. Then, we classified all UPF to 18 subgroups, as reported in our previous study (26,27). These subgroups were adapted from UPF subcategories reported in Martinez Steele et al. (**Supplemental Table 1**) (17).

FNDDS updates its food codes every cycle by discontinuing some food codes, adding new food codes, and changing descriptions or recipes for existing food codes. To ensure consistency, food codes with identical food descriptions and ingredients that appear in the 2013-2014, and 2021-2023 cycles were assigned the same Nova category. Compared to the 2013-2014 cycle, we found that 2,464 new unique food codes were added in the 2021-2023 cycle. Upon inspecting these new food codes manually, they had unspecified information on flavors, fat types, brand names, meat parts, or had a broader description (instead of tofu desserts, it said non-dairy). Of the 2,464 new food codes, 1,513 codes (62%), 284 codes (11%), 160 codes (6%), and 489 codes (20%) were classified as unprocessed or minimally processed foods, processed culinary ingredients, processed foods, and UPF, respectively.

For downstream analyses, we calculated UPF and UPF subgroups as percent of total energy by summing total energy content of all foods and beverages reported in the 24-hour recall period. For recipe foods, we summed energy content of underlying ingredients instead. Energy intake values for ingredients were obtained from cycle-specific FNDDS (29).

### Development of AI software

#### Transfer learning

To develop our program, we trained and validated our model at the food description and ingredient level. We concatenated descriptive information of each food and the list of ingredients into a single string in two cycles of NHANES: 2013-2014, and 2021-2023, e.g., “Food description: hamburger. Ingredients: ground beef, bread, cheese, lettuce, salt, pepper”, which were used as input to LLMs.

Recent LLMs typically adopt the transformer architecture (30) which uses the attention mechanism as a key building block. Attention is motivated by how information is processed by humans, who tend to concentrate on the most relevant information rather than all the information together. In natural language processing (NLP), the attention mechanism uses relevant contextual information to adjust the meaning of words or tokens, hence capturing complex and nuanced meanings of texts. There are many publicly available LLMs pre-trained on massive datasets, such as Llama (10,11), GLM (12), Qwen (13), and Gemma (31,32). Each of them has billions of parameters and was trained on thousands of Graphic Processing Units (GPUs). Because they were not developed to classify foods directly, we adopted a transfer learning approach. First, we acquired the pre-trained Llama-3.2-1B model (10) from Hugging Face (33) as our base model. We selected Llama, a relatively light model, which could help individuals without GPUs or large storage capacity use our program in their own computing environment. Second, we trained these models for classification of foods using manually-labeled Nova categories in 2013-2014 and 2021-2023 cycles. This step is referred to as *fine-tuning* in deep learning. Fine-tuning typically retrains a small subset of the parameters rather than all parameters (typically billions), which significantly reduces computational cost. We adopted Low-Rank Adaptation (LoRA) (34) as our fine-tuning algorithm, which freezes the pre-trained weights and injects low-rank updates to each layer of the network, reducing the number of trainable parameters. We set the rank of the low-rank decomposition to 16, which led to 7% (860k) of the parameters being trainable. In all scenarios, we trained the model for three epochs and set the learning rate to 2.0 × 10^-4^.

#### Model training and validation

We conducted several tests to evaluate the performance of the fine-tuned Llama (**Figure 1A**). We calculated in-cycle and cross-cycle prediction accuracy, defined as the percentage of foods that are correctly predicted (overall; each Nova category; 18 subgroups within UPF) compared to manual classification.

**Figure 1.**
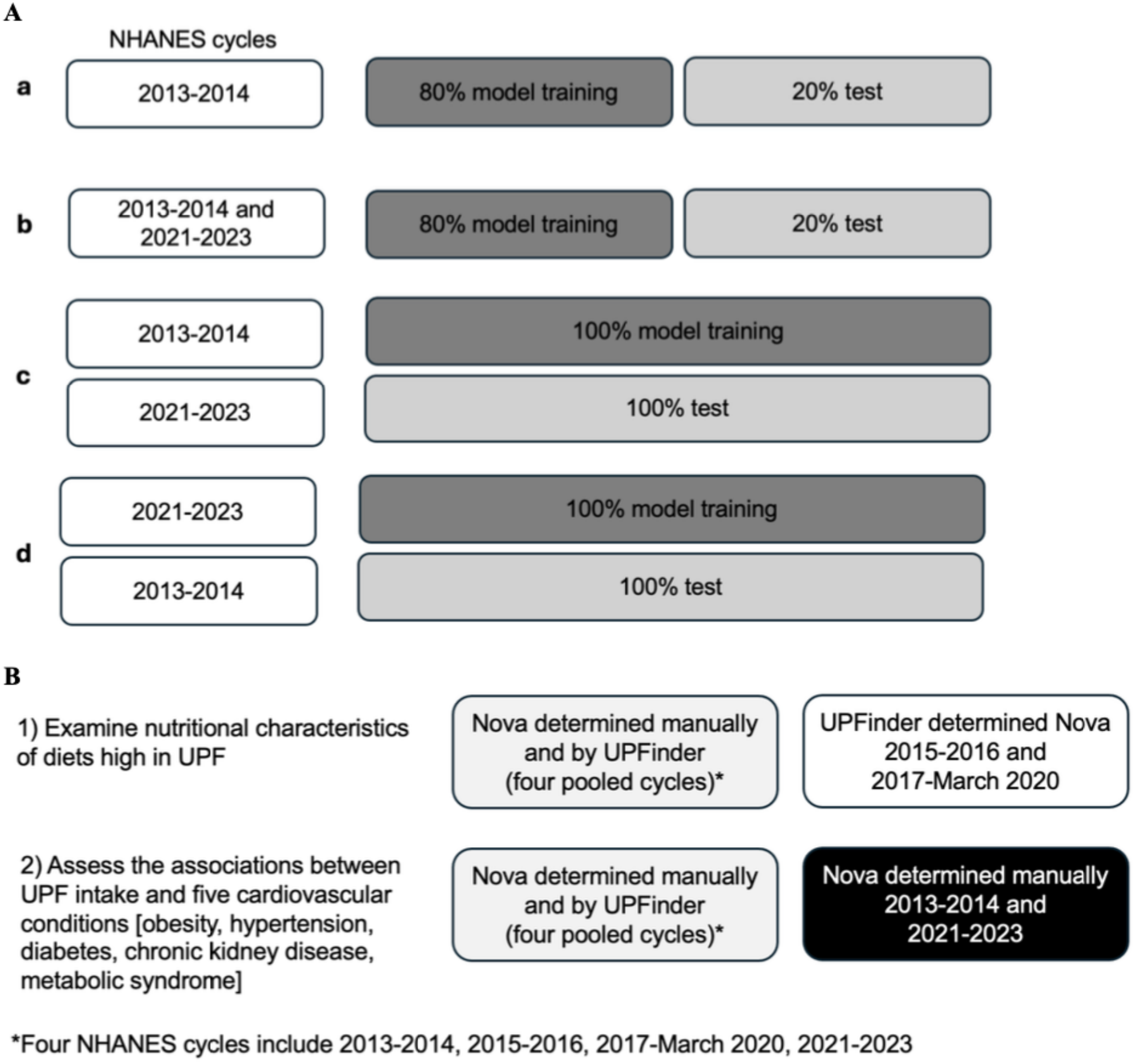
Study Design (A) Model training and prediction scheme (B) Validation of the UPFinder

In-cycle accuracy was evaluated in two ways. First, the 2013–2014 cycle was split into 80% training and 20% test data at the food and ingredient level [i.e., each row is a food with an ingredient for example, pizza with cheese (food description) tomato sauce (ingredient)]; the base model was fine-tuned on the training set, and accuracy was evaluated on the held-out test set. Second, we pooled the 2013–2014 and 2021–2023 cycles into a single dataset and applied the same 80/20 split. Cross-cycle accuracy was evaluated by training on one cycle and testing on the other. We first trained on the 2013–2014 dataset and tested on the 2021–2023 dataset, then reversed the designation, training on the 2021–2023 dataset and testing on the 2013–2014 dataset. To construct the final prediction model, we fine-tuned on pooled data from the combined 2013–2014 and 2021–2023 datasets and used the resulting model to predict Nova categories for the two cycles in between (2015-2016, 2017-March 2020). For the UPF subgroups, we fine-tuned on the 2013-2014 and 2021-2023 combined data sets using an 80/20 training/test split, then applied the model trained on the 80% training set to predict UPF subgroups for 2015-2016 and 2017-March 2020 cycles. All fine-tuning and prediction were conducted on an L40S GPU (NVIDIA, Santa Clara, California) on the University of Washington Hyak computing cluster. For all downstream analyses, we (a) pooled all four cycles (2013-2014; 2015-2016; 2017-March 2020; 2021-2023) into a single dataset, where food processing levels were identified manually and by LLM, and (b) two cycles (2013-2014; 2021-2023) where food processing levels were determined manually.

#### Covariates

We adjusted potential confounders that could influence UPF intake and prevalent cardiometabolic conditions (5,35). Participants reported sociodemographic characteristics (age, sex, race/ethnicity, education, income), health behaviors (smoking, physical activity), medical history, and medication use. Participants self-identified their race and ethnicity. These responses were used to categorize participants as Mexican American; Other Hispanic; Non-Hispanic Asian, Non-Hispanic Black; Non-Hispanic White; Other Race. Education was analyzed as less than 9^th^ grade, 9-11^th^ grade, high school graduate/GED or equivalent, some college or associate degree, and college graduate or above. We used the ratio of family income to poverty, which was calculated by NHANES. Participants reported frequency and duration of physical activity in a typical week. We calculated number of days physically active in a typical week. We additionally included study cycle as a covariate to account for temporal changes in dietary data collection and health outcomes. The same set of covariates were used for all outcomes in the association analyses.

#### Cardiometabolic conditions

We ascertained five prevalent cardiometabolic conditions: 1) obesity, 2) hypertension, 3) diabetes, 4) CKD, and 5) metabolic syndrome. Trained NHANES staff measured participants’ weight (kg) and height (cm), which was used to calculate body mass index (BMI, in kg/m^2^). Obesity was considered as BMI of ≥30 kg/m^2^. Blood pressure was measured up to four times using a mercury sphygmomanometer by trained personnel in 2013-2014 and 2015-2016 cycles and oscillometric device (Omron HEM-907XL) in 2017-March 2020 and 2021-2023 cycles. We used the mean of last two blood pressure, and added 1.5 mm Hg to systolic blood pressure (SBP) measured using oscillometric device and subtracted 1.3 mm Hg from diastolic blood pressure (DBP) measured using oscillometric device, consistent with a prior study (36). Hypertension was defined as SBP ≥140 mm Hg, DBP ≥ 90 mm Hg, or doctor’s diagnosis of high blood pressure. Diabetes was defined as fasting glucose ≥126 mg/dL, or doctor’s diagnosis. CKD was defined as reduced estimated glomerular filtration rate (≤ 60 ml/min/1.73m^2^) calculated using serum creatinine with the 2021 race-free CKD Epidemiology Collaboration (CKD-EPI) equation or urine albumin-to-creatinine ratio of ≥30 mg/g (37,38). Metabolic syndrome was defined as having at least three of the following components in the National Cholesterol Education Program Adult Treatment Panel III (NCEP ATP III) guidelines (39): (1) hyperglycemia (fasting glucose ≥ 100 mg/dL or current use of medication for diabetes), (2) hypertriglyceridemia (triglycerides ≥ 150 mg/dL or current use of medication for dyslipidemia), (3) low high-density lipoprotein (HDL)-cholesterol (C) (<40 mg/dL in males or <50 mg/dL in females), (4) elevated blood pressure (SBP ≥ 130 mmHg, DBP ≥ 85 mmHg, or current use of medication for hypertension), and (5) abdominal obesity (waist circumference > 102 cm in males or > 88 cm in females). Although individual components of metabolic syndrome conceptually overlap with other cardiometabolic conditions, metabolic syndrome was included as a separate outcome as it captures clustering of cardiometabolic risk factors. Individuals with metabolic syndrome may not have obesity or hypertension, and individuals with hypertension or obesity may not have metabolic syndrome. Then, we examined the associations between UPF exposures and all biomarkers (e.g., blood pressure, fasting glucose) that constituted each of these conditions.

#### Statistical Analysis

All analyses accounted for the complex survey design using appropriate survey weights. Raw weights are created by NHANES to account for the complex survey design, non-response, and post-stratification adjustment (21). After food and ingredient-level training and validation, we conducted the following participant-level epidemiologic analyses. First, we examined baseline characteristics of the study participants by each NHANES cycle using means (robust standard errors) for continuous variables and proportions for categorical variables, computed using the survey package in R (40). Each observation was weighted by its raw weight within the cycle, i.e., for variable *y*, the sample mean was *ȳ*=∑*_i_ w_i_y_i_*/∑*_i_w_i_*, where the sum was taken over subjects within the cycle, weighted by *w_i_*. Standard errors were computed using the Taylor linearization approach as implemented in the survey package.

Second, we examined nutritional characteristics of the diets high in UPF according to quartiles of UPF in the *middle two cycles* (2015-2016; 2017-March 2020), where UPF intake was determined using LLM, and then in the four pooled cycles, where UPF was determined manually and by LLM (**Figure 1B**). Macronutrients were summarized as percent of energy and fiber, cholesterol, and micronutrients were summarized as per 1,000 kcal according to quartiles of UPF. Sample means and standard errors were computed using the same approach as described in the last paragraph, as implemented by the survey package (40). However, since this analysis pooled all four cycles, we used pooled weights recommended by NHANES.

Third, we investigated the association between per 10-percentage-point increase in the proportion of total energy intake from UPF and prevalent cardiometabolic outcomes. We conducted a complete case analysis. We used the four pooled cycles (UPF was determined manually and by LLM), and the first and last cycles (2013-2014; 2021-2023, UPF was determined manually). We used multivariable logistic regression models for binary outcomes (prevalent obesity, hypertension, diabetes, CKD, metabolic syndrome) and multivariable linear regression models for continuous variables (biomarkers that constituted each of these conditions), adjusting for sociodemographic characteristics (age, sex, race/ethnicity, education, poverty to income ratio), total energy intake, health behaviors (smoking, physical activity), and study cycle. We did not adjust for BMI or other clinical characteristics, as they may be mediators of the association between UPF intake and prevalent conditions. The analyses were performed using the svyglm function in the survey package (40), which used four-cycle pooled weights to estimate regression coefficients and standard errors. We repeated all analyses using UPF as a categorical variable (quartiles), and 18 subgroups within UPF. We evaluated the assumptions of the regression model, including multicollinearity, linear assumption with respect to the exposure (UPF consumption) and influential observations. We did not find substantial multicollinearity in the data, with the generalized variance inflation factor (GVIF) =1.1 for UPF consumption and ≤1.55 across all covariates (**Supplemental Table 2**). We also did not find evidence of violation of the linear assumption with respect to UPF consumption, with none of the coefficients for the UPF quadratic term reaching nominal significance (p<0.05) across all outcomes (**Supplemental Table 3**). When we fit the model in the 4 pooled cycles with UPF consumption and its quadratic terms as exposures, the maximum dfbeta across all observations is <0.25 for most outcomes, indicating that deleting any single observation cannot alter the effect estimation for UPF by 0.25 standard errors. Larger maximum dfbetas were observed for fasting glucose (0.74) and HDL cholesterol (0.63). Multiple testing was adjusting false discovery rate (FDR) <0.05. For total UPF consumption, FDR correction was performed across all outcomes (binary and continuous). For UPF subgroups, FDR correction was performed across all outcomes and all UPF subgroups simultaneously.

To assess the effect of missing data on the results, we performed multiple imputation using the R package mice (41). In one experiment, we imputed the missing data in covariates only. In another experiment, we imputed missing data in covariates and outcomes together. We performed 20 imputations and set the maximum number of iterations to 5. We fit the regression model for each imputed dataset and pooled the estimates and standard errors using Rubin’s method. As a sensitivity analysis, we examined the association between per 10-percentage-point-increase in the proportion of total energy intake from UPF and prevalent conditions in the two manually-labeled cycles (2013-2014; 2021-2023) separately to assess if changes in food codes in FNDDS significantly impacted direction of the association. We used R version 4.5.2 for all downstream analyses.

## Results

### Characteristics of study participants

Across the four pooled 2013-2023 cycles, approximately half of the participants were females, and approximately one-third of the participants were Mexican American, other Hispanic, non-Hispanic Asian, or non-Hispanic black (**Table 1**). Compared to the 2013-2014 cycle, those in the later cycles were less likely to have family income below 130% of poverty level. In adults (≥20 years old), those in the later cycles were less likely to have CKD, but more likely to have higher BMI, diabetes, diastolic blood pressure, and waist circumference.

**Table 1.** Characteristics of study participants in NHANES 2013-2023.

|  | 2013-2014 | 2015-2016 | 2017-March 2020 | 2021-2023 |
|---|---|---|---|---|
| N, sample size | 7,441 | 7,117 | 10,262 | 5,729 |
| Age group |  |  |  |  |
| Early childhood (<6y) | 617 (4.9%) | 586 (5.0%) | 810 (5.0%) | 333 (4.5%) |
| Children (6-<12y) | 987 (8.1%) | 969 (8.3%) | 1265 (8.1%) | 534 (7.7%) |
| Adolescents (12-<20y) | 1184 (11.1%) | 1070 (10.9%) | 1532 (10.6%) | 664 (10.9%) |
| Adults (>=20y) | 4653 (75.9%) | 4492 (75.8%) | 6655 (76.3%) | 4198 (76.9%) |
| Age, years | 38.6 (0.6) | 38.8 (0.7) | 39.4 (0.6) | 40.1 (0.6) |
| Female sex | 3811 (50.6%) | 3634 (51.6%) | 5243 (51.3%) | 3109 (50.3%) |
| Race/ethnicity |  |  |  |  |
| Mexican American | 1202 (10.3%) | 1324 (10.3%) | 1251 (9.6%) | 453 (7.9%) |
| Other Hispanic | 683 (5.9%) | 892 (6.4%) | 924 (7.4%) | 619 (9.9%) |
| Non-Hispanic White | 2880 (63.5%) | 2382 (62.6%) | 3743 (61.4%) | 3299 (59.6%) |
| Non-Hispanic Black | 1615 (11.8%) | 1508 (11.3%) | 2663 (11.3%) | 683 (10.9%) |
| Non-Hispanic Asian | 731 (5.2%) | 663 (5.3%) | 999 (5.3%) | 273 (5.5%) |
| Other Hispanic | 683 (5.9%) | 892 (6.4%) | 924 (7.4%) | 619 (9.9%) |
| Ratio of family income to poverty level |  |  |  |  |
| <130% | 2935 (28.0%) | 2472 (23.4%) | 3321 (22.2%) | 1369 (20.5%) |
| 130-<350% | 2489 (34.5%) | 2843 (37.5%) | 3909 (34.7%) | 2163 (37.7%) |
| ≥350% | 2017 (37.4%) | 1802 (39.1%) | 3032 (43.1%) | 2197 (41.8%) |
| Number of days physically active (2013-March 2020) or frequency of MVPA (2021-2023)<sup>1</sup> | 4.5 (0.1) | 5.1 (0.2) | 5.5 (0.2) | 25.4 (3.8)<sup>1</sup> |
| Body mass index, kg/m<sup>2</sup> | 27.2 (0.2) | 27.3 (0.2) | 27.7 (0.2) | 27.8 (0.2) |
| Body mass index category |  |  |  |  |
| Underweight | 1352 (11.7%) | 1285 (12.0%) | 1733 (12.0%) | 735 (11.3%) |
| Normal weight | 2334 (30.3%) | 2040 (28.4%) | 2795 (26.5%) | 1559 (26.8%) |
| Overweight | 1765 (27.2%) | 1751 (27.7%) | 2480 (26.8%) | 1525 (28.0%) |
| Obese | 1990 (30.7%) | 2041 (31.9%) | 3254 (34.8%) | 1910 (33.9%) |
| Prevalent hypertension,<sup>2</sup> % | 1977 (30.5%) | 1931 (28.3%) | 3081 (30.6%) | 1931 (28.9%) |
| Prevalent diabetes,<sup>3</sup> % | 695 (9.2%) | 779 (10.2%) | 1210 (10.3%) | 692 (10.4%) |
| Prevalent CKD,<sup>4</sup> % | 1073 (13.6%) | 1046 (13.1%) | 1586 (13.2%) | 893 (13.0%) |
| Prevalent metabolic syndrome,<sup>5</sup> % | 889 (36.6%) | 876 (41.5%) | 1421 (39.3%) | 735 (30.0%) |
| Fasting glucose, mg/dL | 104.3 (0.7) | 108.8 (1.1) | 108.4 (0.8) | 107.2 (1.0) |
| Triglycerides, mg/dL | 115.4 (2.8) | 113.5 (2.7) | 108.7 (2.8) | 121.5 (2.1) |
| HDL-C, mg/dL | 53.1 (0.4) | 55.0 (0.7) | 53.6 (0.4) | 53.7 (0.5) |
| Systolic blood pressure, mm Hg | 119.0 (0.4) | 120.4 (0.4) | 120.4 (0.4) | 119.8 (0.3) |
| Diastolic blood pressure, mm Hg | 68.0 (0.4) | 68.1 (0.4) | 70.3 (0.2) | 71.3 (0.3) |
| Waist circumference, cm | 92.7 (0.5) | 93.2 (0.4) | 93.7 (0.5) | 94.1 (0.6) |

Values are means ± standard errors for continuous variables and *n* (percentages) for categorical variables. All analyses accounted for the complex survey design of NHANES by using appropriate sample weights.
<sup>1</sup> Physical activity was computed for adolescents and adults (≥12 years of age), and included number of days of vigorous and moderate work-related activity, walking or bicycling, and vigorous and moderate recreational activities in the past 7 days. In the 2021-2023 cycle, similar questions were not asked. Value represents frequency of moderate and vigorous physical activity (MVPA) per week.
<sup>2</sup> Hypertension was defined as SBP ≥140 mm Hg, DBP ≥ 90 mm Hg, or doctor’s diagnosis of high blood pressure.
<sup>3</sup> Diabetes was defined as fasting glucose ≥126 mg/dL, or doctor’s diagnosis.
<sup>4</sup> Chronic kidney disease (CKD) was defined as estimated glomerular filtration rate (≤ 60 ml/min/1.73m<sup>2</sup>) or urine albumin-to-creatinine ratio of ≥30 mg/g.
<sup>5</sup> Having at least three of the following conditions: 1) hyperglycemia (fasting glucose ≥ 100 mg/dL or current use of medication for diabetes), (2) hypertriglyceridemia (triglycerides ≥ 150 mg/dL or current use of medication for dyslipidemia), (3) low high-density lipoprotein (HDL)-cholesterol (C) (<40 mg/dL in male or <50 mg/dL in female), (4) elevated blood pressure (systolic ≥ 130 mmHg, diastolic ≥ 85 mmHg, or current use of medication for hypertension), and (5) abdominal obesity (waist circumference > 102 cm in males or > 88 cm in females).

### Prediction accuracy

Our model achieved high prediction accuracy overall compared to manual classification across all scenarios (**Figure 2A to 2D**). Overall prediction accuracy was 97.5% in one cycle (2013-2014 cycle) where UPFinder was fine-tuned on 80% of the manually determined Nova categories within this cycle (**Figure 2A**). Overall prediction accuracy was higher (97.9%) when UPFinder was fine-tuned on 80% of the foods in two combined cycles (2013-2014 and 2021-2023) compared to one cycle (**Figure 2B**). In these two combined cycles, UPFinder achieved an accuracy of 96.2% for identifying UPF (Nova 4), near-perfect accuracy for identifying processed culinary ingredients (Nova 2, 99.5%), but lower prediction accuracy for identifying processed foods (Nova 3, 91.4%). Cross-cycle prediction accuracy overall (range = 94.4-94.7%) was lower than in-cycle accuracy (range 97.5-97.9%) **(Figure 2C**; **Figure 2D)**. Similar to in-cycle accuracy, UPF had higher cross-cycle prediction accuracy (range = 91.5-92.3%), but processed foods had the lowest prediction accuracy (range = 75.0-84.9%).

**Figure 2.**
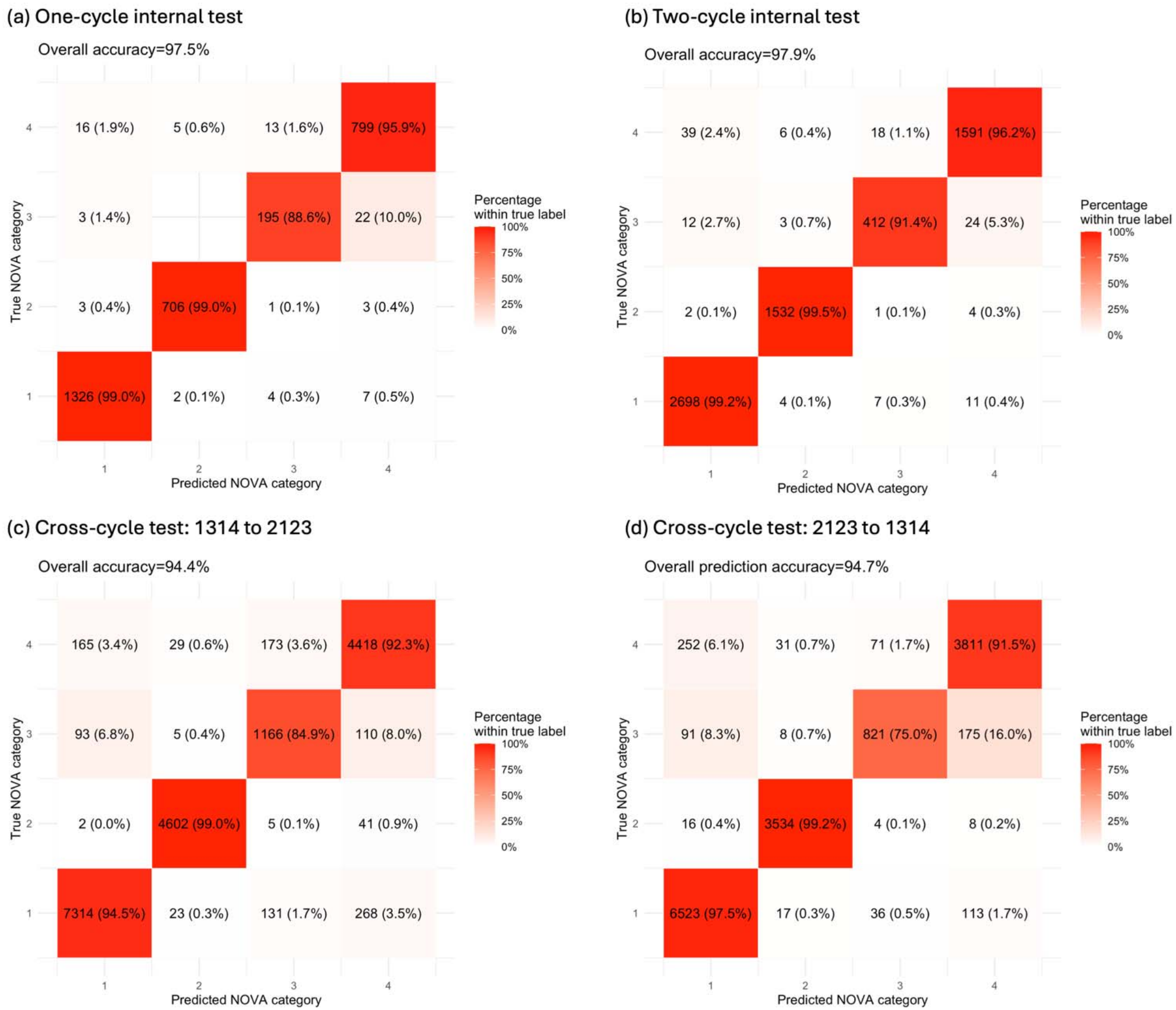
Within- and cross-cycle prediction accuracy of UPFinder to determine food processing levels according to the Nova category. (A) 2013-2014 cycle only, 80%/20% training/testing split. (B) 2013-2014 and 2021-2023 cycles combined, 80%/20% training/testing split. (C) Model was trained on 2013-2014 and tested on 2021-2023. (D) Model was trained on 2021-2023 and tested on 2013-2014. Category 1 represents unprocessed or minimally processed foods; category 2 represents processed culinary ingredients; category 3 represents processed foods; category 4 represents ultra-processed foods.

For the 18 subgroups within UPF, 13 out of 18 food groups achieved above 90% prediction accuracy when we used 80% of the combined 2013-2014 and 2021-2023 as training data and the remaining 20% as test data (**Figure 3**). However, accuracy was lower for two food groups [13-Milk-based desserts (60%); 14 - French fries and other potato products (69.2%)].

**Figure 3.**
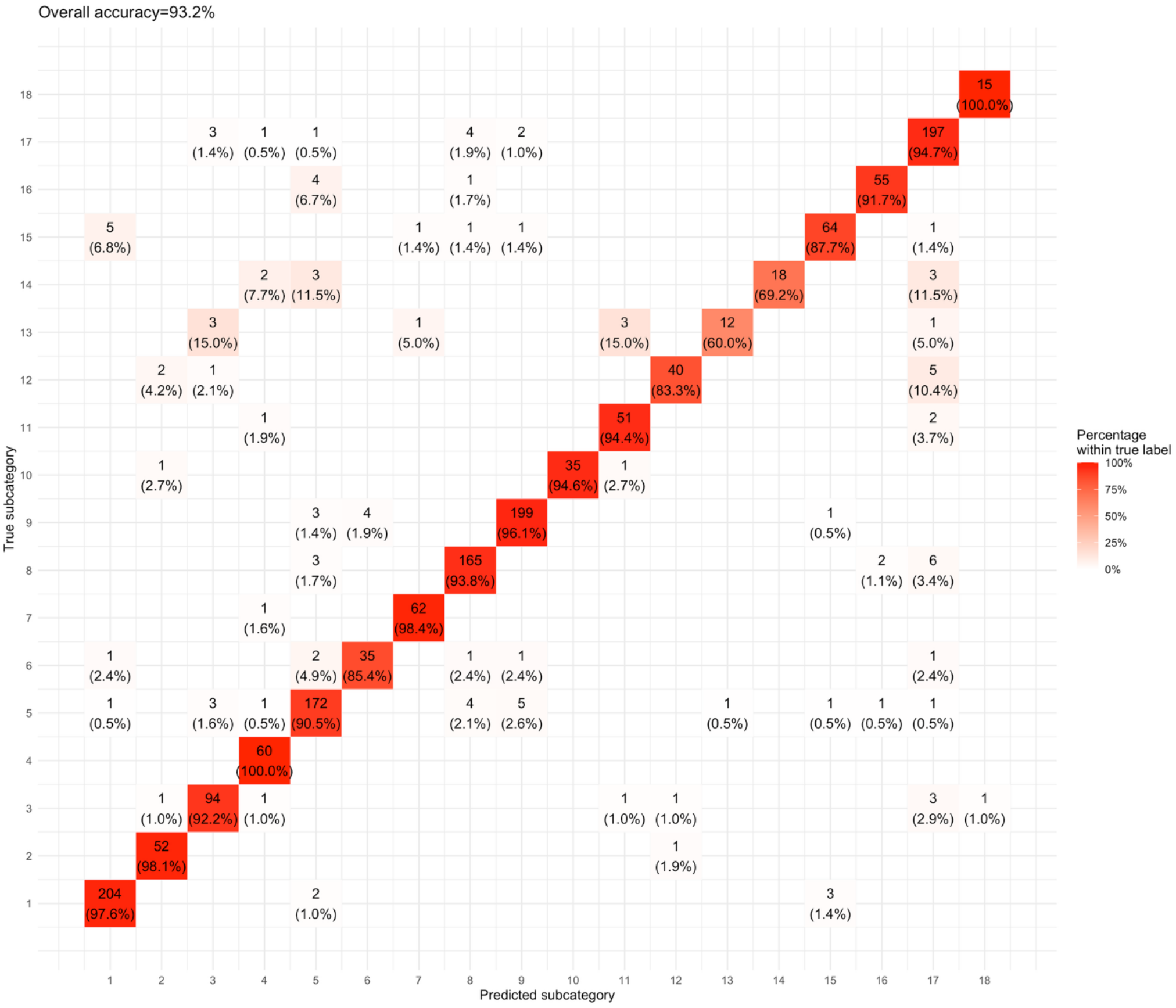
Prediction accuracy of UPFinder to predict subgroups of ultra-processed foods (UPF, Nova Category 4). UPF was divided into 18 subgroups. UPFinder was trained and tested on manually labelled UPF subgroups across the combined 2013-2014 and 2021-2023 data sets with an 80%/20% train/test split. See **Supplementary Table 1** for the definitions of UPF subgroups

### Nutritional characteristics of diets high in UPF

We then examined nutritional characteristics of diets according to quartiles of UPF in the *middle two cycles* (2015-2016 and 2017-March 2020) where UPF was determined by LLM. Compared to those in the lowest quartile of UPF, those in the highest quartile had greater total fat, saturated fat, and polyunsaturated fat intake as percent of energy and sodium, but lower protein as percent of energy, cholesterol, fiber, potassium, calcium, phosphorus, magnesium, iron, zinc, vitamin A, C, E, thiamin, riboflavin, niacin, B6, B12, and folate (**Table 2**). These characteristics were nearly identical in the four pooled NHANES cycles in which Nova categories were determined manually and by UPFinder (**Supplemental Table 4**).

**Table 2.**
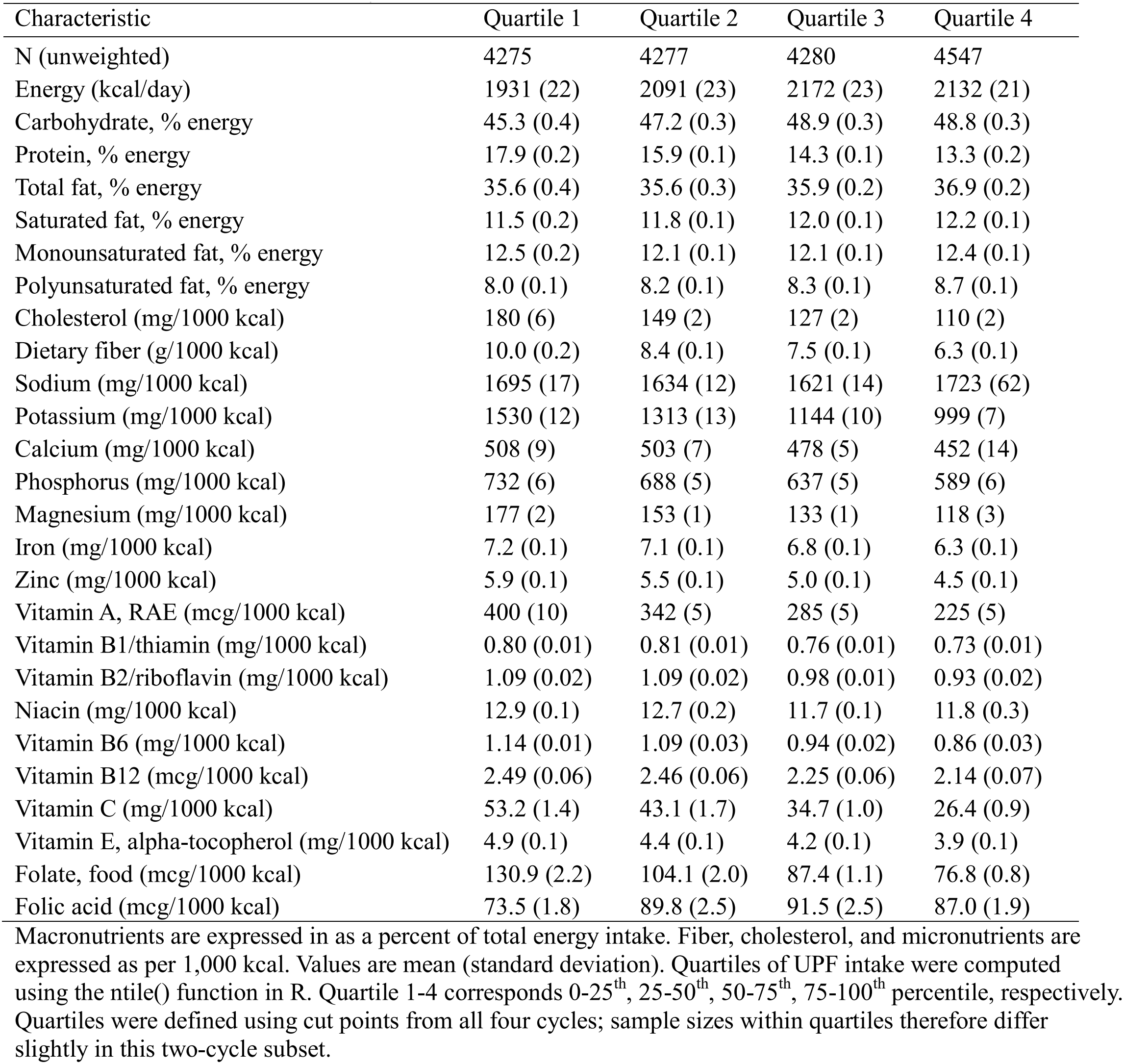
Nutritional characteristics of diets according to quartiles of UPF intake (determined by UPFinder) for 2015-2016 and 2017-March 2020 cycles.

| Characteristic | Quartile 1 | Quartile 2 | Quartile 3 | Quartile 4 |
|---|---|---|---|---|
| N (unweighted) | 4275 | 4277 | 4280 | 4547 |
| Energy (kcal/day) | 1931 (22) | 2091 (23) | 2172 (23) | 2132 (21) |
| Carbohydrate, % energy | 45.3 (0.4) | 47.2 (0.3) | 48.9 (0.3) | 48.8 (0.3) |
| Protein, % energy | 17.9 (0.2) | 15.9 (0.1) | 14.3 (0.1) | 13.3 (0.2) |
| Total fat, % energy | 35.6 (0.4) | 35.6 (0.3) | 35.9 (0.2) | 36.9 (0.2) |
| Saturated fat, % energy | 11.5 (0.2) | 11.8 (0.1) | 12.0 (0.1) | 12.2 (0.1) |
| Monounsaturated fat, % energy | 12.5 (0.2) | 12.1 (0.1) | 12.1 (0.1) | 12.4 (0.1) |
| Polyunsaturated fat, % energy | 8.0 (0.1) | 8.2 (0.1) | 8.3 (0.1) | 8.7 (0.1) |
| Cholesterol (mg/1000 kcal) | 180 (6) | 149 (2) | 127 (2) | 110 (2) |
| Dietary fiber (g/1000 kcal) | 10.0 (0.2) | 8.4 (0.1) | 7.5 (0.1) | 6.3 (0.1) |
| Sodium (mg/1000 kcal) | 1695 (17) | 1634 (12) | 1621 (14) | 1723 (62) |
| Potassium (mg/1000 kcal) | 1530 (12) | 1313 (13) | 1144 (10) | 999 (7) |
| Calcium (mg/1000 kcal) | 508 (9) | 503 (7) | 478 (5) | 452 (14) |
| Phosphorus (mg/1000 kcal) | 732 (6) | 688 (5) | 637 (5) | 589 (6) |
| Magnesium (mg/1000 kcal) | 177 (2) | 153 (1) | 133 (1) | 118 (3) |
| Iron (mg/1000 kcal) | 7.2 (0.1) | 7.1 (0.1) | 6.8 (0.1) | 6.3 (0.1) |
| Zinc (mg/1000 kcal) | 5.9 (0.1) | 5.5 (0.1) | 5.0 (0.1) | 4.5 (0.1) |
| Vitamin A, RAE (mcg/1000 kcal) | 400 (10) | 342 (5) | 285 (5) | 225 (5) |
| Vitamin B1/thiamin (mg/1000 kcal) | 0.80 (0.01) | 0.81 (0.01) | 0.76 (0.01) | 0.73 (0.01) |
| Vitamin B2/riboflavin (mg/1000 kcal) | 1.09 (0.02) | 1.09 (0.02) | 0.98 (0.01) | 0.93 (0.02) |
| Niacin (mg/1000 kcal) | 12.9 (0.1) | 12.7 (0.2) | 11.7 (0.1) | 11.8 (0.3) |
| Vitamin B6 (mg/1000 kcal) | 1.14 (0.01) | 1.09 (0.03) | 0.94 (0.02) | 0.86 (0.03) |
| Vitamin B12 (mcg/1000 kcal) | 2.49 (0.06) | 2.46 (0.06) | 2.25 (0.06) | 2.14 (0.07) |
| Vitamin C (mg/1000 kcal) | 53.2 (1.4) | 43.1 (1.7) | 34.7 (1.0) | 26.4 (0.9) |
| Vitamin E, alpha-tocopherol (mg/1000 kcal) | 4.9 (0.1) | 4.4 (0.1) | 4.2 (0.1) | 3.9 (0.1) |
| Folate, food (mcg/1000 kcal) | 130.9 (2.2) | 104.1 (2.0) | 87.4 (1.1) | 76.8 (0.8) |
| Folic acid (mcg/1000 kcal) | 73.5 (1.8) | 89.8 (2.5) | 91.5 (2.5) | 87.0 (1.9) |

Macronutrients are expressed in as a percent of total energy intake. Fiber, cholesterol, and micronutrients are expressed as per 1,000 kcal. Values are mean (standard deviation). Quartiles of UPF intake were computed using the ntile() function in R. Quartile 1-4 corresponds 0-25<sup>th</sup>, 25-50<sup>th</sup>, 50-75<sup>th</sup>, 75-100<sup>th</sup> percentile, respectively. Quartiles were defined using cut points from all four cycles; sample sizes within quartiles therefore differ slightly in this two-cycle subset.

### UPF and cardiometabolic outcomes

When we pooled four NHANES cycles, each 10% higher energy from UPF was associated with 5-8% greater odds of obesity [odds ratio (OR), 1.08, 95% confidence interval (CI), 1.06, 1.11] metabolic syndrome (OR, 1.08, 95% CI: 1.06, 1.11), diabetes (OR, 1.05, 95% CI, 1.02, 1.09), and hypertension (OR, 1.06, 95% CI: 1.04, 1.09), but not CKD (OR, 1.03, 95% CI: 1.00, 1.06) (FDR-adjusted p value for all tests >0.05, **Figure 4A; Supplemental Table 5**). We found consistent results in the two cycles where UPF was determined manually (FDR-adjusted p value for all tests >0.05) but with wider confidence intervals. Each 10% higher energy from UPF was associated with greater BMI, waist circumference, fasting glucose, and diastolic blood pressure in the four pooled cycles, but diastolic blood pressure was not statistically significant in the two cycles where UPF was determined manually (**Figure 4B**). Similar findings were observed when UPF was analyzed as quartiles (**Supplemental Figure 2A; Supplemental Figure 2B**). In the pooled four NHANES cycles, compared to those in the lowest quartile of UPF, those in the highest quartile of UPF had 37-51% greater odds of obesity (OR, 1.51, 95% CI: 1.29, 1.62) metabolic syndrome (OR, 1.40, 95% CI: 1.21, 1.74), diabetes (OR, 1.37, 95% CI: 1.06, 1.76), and hypertension (OR, 1.40, 95% CI: 1.22, 1.62) (**Supplemental Figure 2A;** Supplemental Table 6).

**Figure 4.**
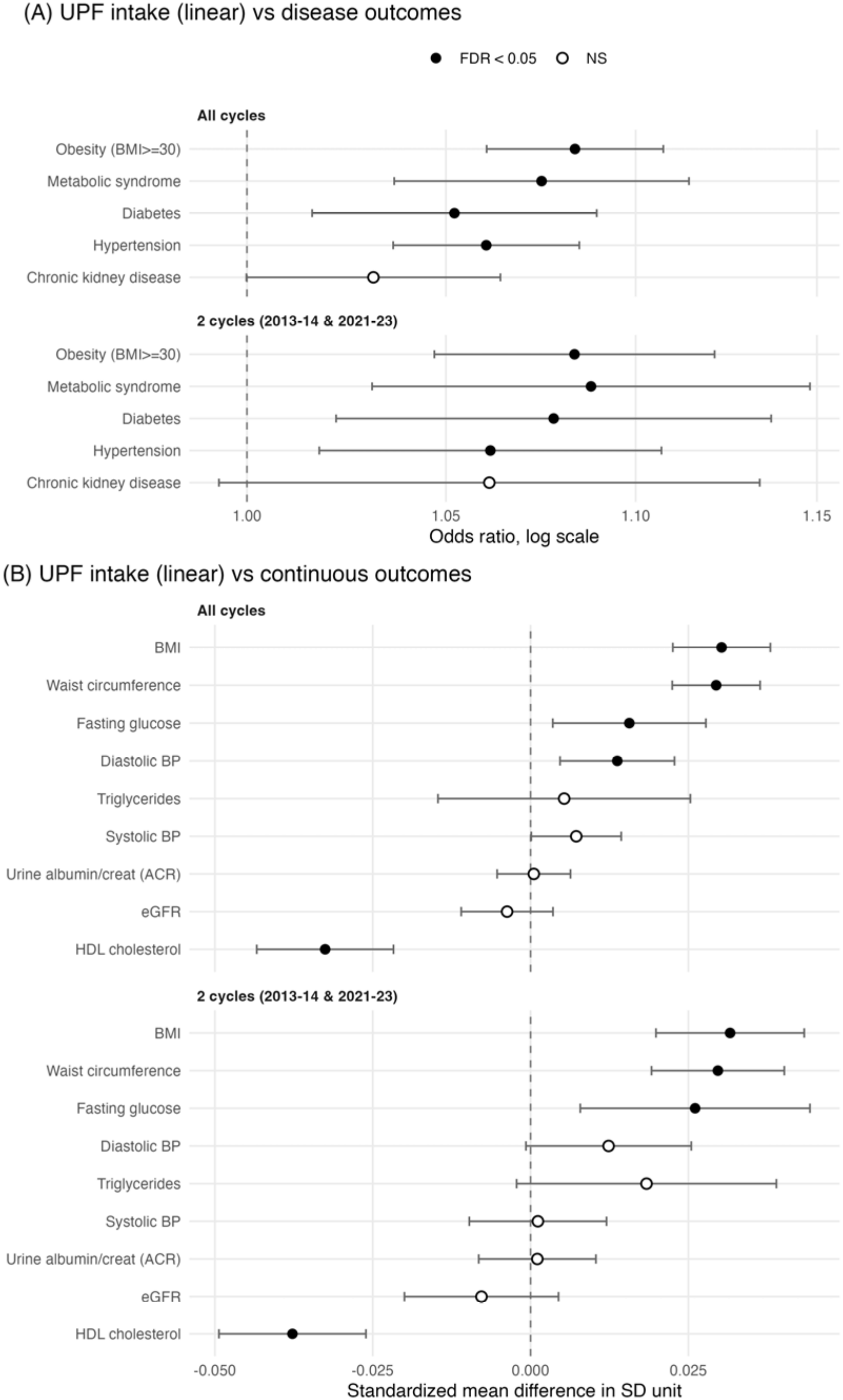
Associations between per 10% higher in total energy from UPF and (A) prevalent cardiometabolic conditions, and (B) biomarkers that constitute these conditions. X-axis represents log odds ratio in panel A or mean difference in SD unit in panel B. Points indicate estimates and horizontal line segments represent 95% confidence intervals. We conducted analyses in all four cycles (NHANES 2013-2014, 2015-2016, 2017-March 2020, 2021-2023) in which Nova categories were determined manually and by large language model (UPFinder) and then cycles (2013-2014, 2021-2023) in which Nova categories were determined manually. We used logistic regression models for binary outcomes and linear regression models for continuous outcomes, adjusting for age, sex, race/ethnicity, total energy intake, education, income, smoking status, physical activity, and study cycle. To account for multiple testing, we used the false discovery rate <0.05. Analyses included adults only (≥20 years). See **Supplemental Table 5 and Supplemental Table 6** for full results.

In the four pooled NHANES cycles, we identified 13 significant UPF subgroups-disease associations (**Figure 5A**). Of these 13 associations, greater intake of six UPF subgroups (sandwiches and hamburgers on bun, French fries and other potato products, soft and fruit drinks, breads and tortillas, frozen and shelf-stable plate meals, reconstituted meat or fish products) were associated with higher odds of prevalent obesity (FDR-adjusted p value for all tests >0.05). Breakfast cereals were inversely associated with prevalent obesity. In the two cycles where UPF was determined manually, we identified only one UPF subgroup-disease association. Salty snacks were associated with greater odds of prevalent diabetes. When we used the two cycles where UPF was determined manually, we found 4 significant UPF subgroups-biomarkers associations (**Figure 5B**). Greater intake of breads and tortillas were associated with higher waist circumference, and lower HDL-C. Soft and fruits drinks were associated with lower HDL-C. Breakfast cereal was associated with lower fasting glucose. These associations were replicated in the four pooled cycles, except for breakfast cereals and fasting glucose. In the four pooled cycles, we identified a total of 25 significant UPF subgroup-biomarker associations. When we used each subgroup within UPF as a categorical variable, we identified 8 significant UPF subgroup and disease associations in the four pooled cycles, but did not find any association in the two cycles where UPF was manually determined (**Supplemental Figure 3A**). Similar trends were observed between quartiles of each UPF subgroup and biomarkers (**Supplemental Figure 3B**).

**Figure 5.**
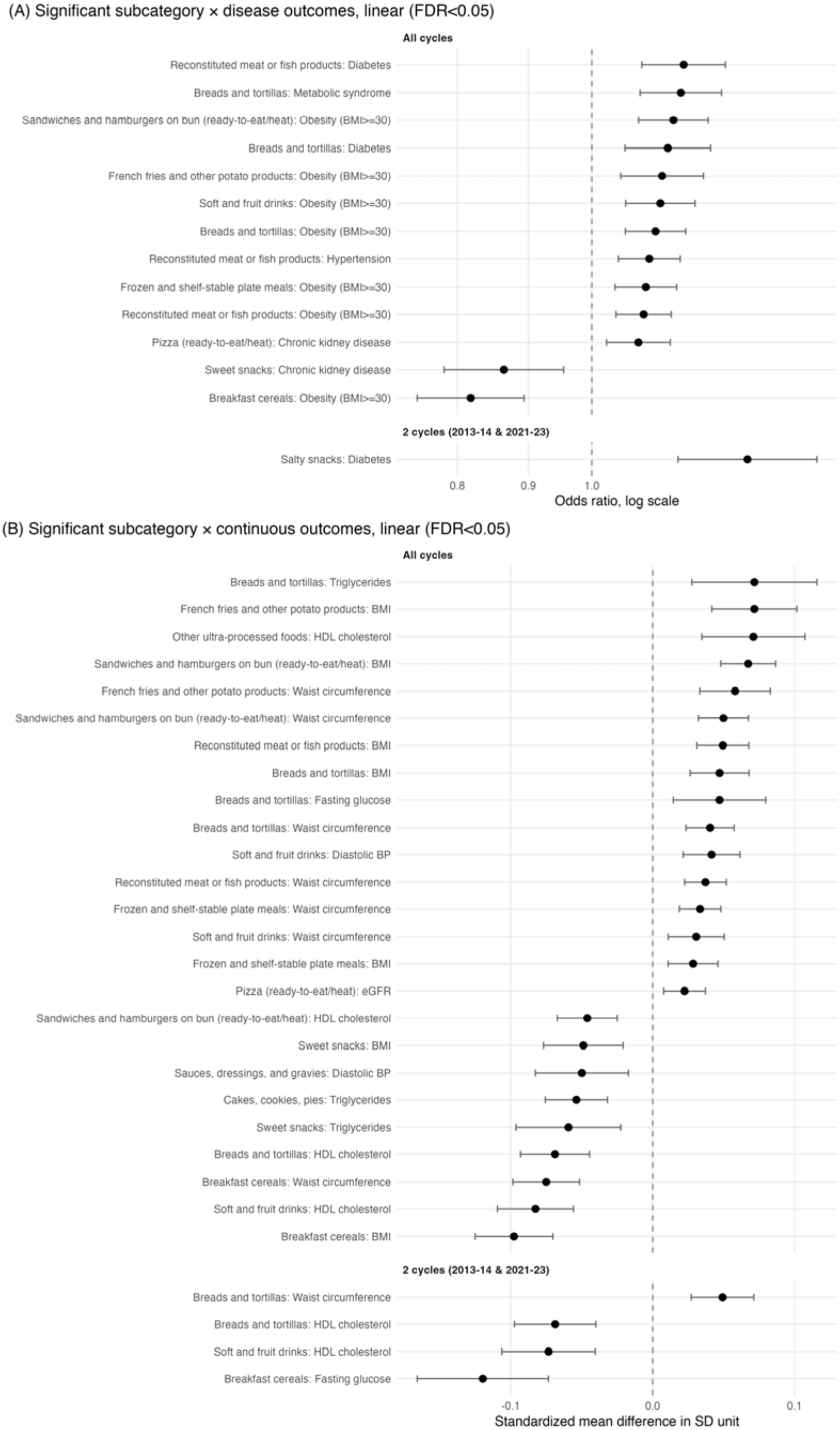
Associations between per 10% higher in total energy from subgroups within UPF (as a continuous variable) and (A) prevalent cardiometabolic conditions, and (B) biomarkers that constitute these conditions. Points indicate estimates and horizontal line segments represent 95% confidence intervals. We conducted analyses in all four cycles (NHANES 2013-2014, 2015-2016, 2017-March 2020, 2021-2023) in which Nova categories were determined manually and by large language model (UPFinder) and then cycles (2013-2014, 2021-2023) in which Nova categories were determined manually. We used multivariable logistic regression models for binary outcomes and linear regression models for continuous outcomes, adjusting for age, sex, race/ethnicity, total energy intake, education, income, smoking status, physical activity, and study cycle. To account for multiple testing, we used the false discovery rate <0.05. Analyses included adults only (≥20 years).

We next assessed the effect of missing data using multiple imputation. Although there was substantial missingness (**Supplemental Table 7**), multiple imputation only led to minimal change in the association results compared to complete-case analysis (**Supplemental Table 8**). As a sensitivity analysis, we examined whether changes in FNDDS coding system could have influenced epidemiologic analysis on UPF intake and cardiometabolic conditions. Each 10% higher energy from UPF was associated with cardiometabolic outcomes in the same direction of association in the 2013-2014 and 2021-2023 cycles, although confidence intervals overlapped 1 for prevalent hypertension and diabetes in the 2013-2014 cycles (**Supplemental Table 9**).

## Discussion

We developed a powerful approach to automatically determine levels of processing according to the Nova framework in 24-hour dietary recalls in NHANES. UPFinder showed excellent prediction accuracy compared to manual assignment. Nutritional characteristics of the diets higher in UPF, determined by LLM, were expectedly lower in dietary fiber and many micronutrients (17–20). Incorporating Nova categories classified using UPFinder, we identified more significant associations for UPF and its subgroups with clinical outcomes compared to manual assignment. These results demonstrate that LLM-based data augmentation expanded the availability of UPF classifications to a larger dataset, thereby increasing statistical power. Compared to previous studies that rely on commercial cloud-based AI or do not provide a software package (15,16), our open-source program has the potential to accelerate numerous research efforts involving UPF.

Our model had the lowest prediction accuracy for processed foods. The previous Canadian study which used a basic language model found similar results (15). In NHANES, training data for processed foods were smaller (7.2% of all foods in 2013-2014 and 2021-2023 cycles), which might explain these results. Our model may have considered processed foods as ambiguous, and may not have distinguished the difference between processed foods and UPF. The difference between processed foods and UPF was a source of confusion and disagreement among nutrition experts (7,8), underscoring that a clearer definition will help improve Nova assignments in our model. Nonetheless, high overall cross-cycle prediction accuracy suggests that our model can greatly expedite classification of foods according to the Nova framework in future NHANES cycles, and help monitor UPF intake over time.

Despite the lower prediction accuracy for processed foods, these results did not impact our analyses of nutritional characteristics of diet and downstream health outcomes. Those with greater UPF intake had lower in protein, dietary fiber, potassium, calcium, magnesium, B vitamins, and vitamins A, C, E. In our prospective studies of UPF and health outcomes (mortality, incident cardiovascular disease, CKD), and in NHANES, those with greater UPF intake generally had higher total energy intake but less fiber and nutrients (17–20). Although nutritional quality is not considered the main driver of UPF-related health risks (18,42,42,43), these expected nutritional characteristics provide further support for using UPFinder to automate identification of UPF in 24-hour dietary recalls.

We found that UPF was associated with greater odds of obesity, hypertension, diabetes, and metabolic syndrome, but not CKD. Dozens of cross-sectional studies and prospective cohorts reported that greater UPF intake is associated with these conditions (3,44). Across the four pooled cycles and two cycles where UPF was identified manually, we observed the most consistent associations between total UPF intake and obesity (BMI, waist circumference). These results are not surprising given that in a domiciled randomized cross-over trial of 20 adults, consuming a UPF diet for 2 weeks increased total energy intake and body weight compared to unprocessed diet (45). Subsequent randomized controlled trials also provide support that UPF increases total energy intake (46,47). We did not find a significant association between total UPF intake and prevalent CKD. One study which used NHANES 2003-2017 found that greater UPF intake was associated with lower eGFR but adjusted for only age, sex, income, and survey cycle (48). Differences in findings may reflect differences in outcome definition and covariate adjustment. We defined CKD as a binary outcome (reduced eGFR or albuminuria), which better aligns with the Kidney Disease: Improving Global Outcomes (KDIGO) guidelines (49), whereas the previous study used eGFR as a continuous variable. We also additionally adjusted for lifestyle characteristics (such as smoking, physical activity) that are considered potential confounders of the association between UPF and CKD. Or the null association may reflect reverse causation, as individuals aware of their CKD receive dietary counseling that may have led them to reduce UPF intake.

Our model classified many subgroups within UPF with high accuracy, which can help facilitate future research on UPF subgroups and health outcomes. As UPF are nutritionally heterogeneous, there are growing calls to examine its subgroups in relation to clinical outcomes (50,51). Foods within UPF (e.g., flavored yogurts, breakfast cereals, confectionery) differ in biological effects and associations with chronic conditions (51–54). When UPF was identified manually and by UPFinder, fried potatoes, soft and fruit drinks, breads and tortillas, frozen and shelf-stable plate meals, and reconstituted meat and fish products were positively associated with prevalent obesity. These foods products often comprise of ‘Western’ dietary pattern, which have been associated with adverse cardiometabolic conditions (55,56). As reported in a previous study, breakfast cereals were inversely associated with obesity and fasting glucose (51). Associations between salty snacks and diabetes, identified only in the cycles where UPF was identified manually, merit future investigation. However, given that the definitions of subgroups within UPF are not standardized, our results should be replicated and UPFinder should be re-trained when standardized subgroup definitions emerge.

UPFinder improves upon previous studies in several ways. First, we tested our model using 24-hour dietary recalls. 24-hour dietary recalls provide more detailed information than FFQ, thus considered a better dietary assessment method to classify foods according to processing levels. Unlike branded food products or food composition tables, the ability to automate classification in 24-hour dietary recalls will directly support biomedical research and advance health science. Second, we used NHANES. These data were reflective of the current food supply and dietary intake of Americans. Third, our model is open-source, and locally deployable. This feature of our tool is essential for preventing data leakage and protecting the privacy and confidentiality of study participants in many federally funded cohort studies.

However, there are several limitations to our study. First, UPFinder was not validated in independent populations. Whether our model is generalizable to other dietary data (e.g., food records) or another data set is yet to be established, and requires further research. Second, we used Llama-3.2-1B, a light-weight LLM as the base model instead of a larger alternative. While this choice may sacrifice some performance, this model can be easily deployed by any researcher without access to powerful GPUs or large storage. Third, although NHANES is nationally representative, dietary patterns of marginalized populations (e.g., American Indians) may not have been captured. Fourth, NHANES 2021-2023 cycle had lower response rates, which may have affected cross-cycle prediction results. Lower cross-cycle prediction may be due to differences in data collection or demographic characteristics, rather than genuine temporal changes in dietary intake. Additionally, the analyses on UPF and cardiovascular conditions may have been affected by changes in data collection methods between cycles (e.g., updates in FNDDS coding) (23), thus should be interpreted within the context of this limitation.

There are limitations of the Nova system. Nova assignment is known to vary across researchers (7,8). Because manual classification is resource-intensive, we could not have multiple researchers assign a Nova category across multiple NHANES cycles in the entire data set or have the manual classification independently validated, which might have led to a higher inter-rater reliability in our study. Encouragingly, our earlier analysis of UPF intake and urinary phthalate levels in one NHANES cycle (2013-2014) (26) yielded similar results to those of Martinez Steele et al. which incorporated multiple cycles (2009-2016) (57), providing indirect evidence that manual Nova assignment in NHANES is consistent. Finally, Nova classification has been criticized for ambiguity (58–60). Although there are efforts to create a more robust definition of UPF, the Nova framework is the most widely used system, and there is no better alternative. Most classification systems designed are descriptive (61–63). Our results suggest that LLM might be useful for a similar descriptive system.

In conclusion, UPFinder is a novel tool that classifies foods in 24-hour dietary recalls according to the Nova framework and subgroups within UPF. Application of UPFinder in future studies could advance our understanding of UPF and its subgroups and health.

## Data Availability

All data produced are available online at https://wwwn.cdc.gov/nchs/nhanes/default.aspx

## Acknowledgements

We thank the staff and participants of the NHANES for their important contributions.

The authors’ responsibilities were as follows – GQ: developed UPFinder-beta, designed the study, conducted statistical analysis, and drafted the paper. CMR contributed to interpretation of data and revised the manuscript critically. HK conceived and designed the study, and drafted the paper.

## Data Sharing

All NHANES data are available online. Analytic codes will be made available from corresponding authors upon reasonable request. UPFinder-beta will be publicly available at Hugging Face (https://huggingface.co/).

## Declaration of Generative AI and AI-assisted technologies in the writing process

Although we used LLM to develop our model, the authors did not use any generative AI or AI-assisted technologies in the writing process.

## Abbreviations

AMPM: Automated Multiple-Pass Method
CKD-EPI: CKD Epidemiology Collaboration
FNDDS: Food and Nutrient Database for Dietary Studies
GPUs: Graphic Processing Units
NCEP ATP III: National Cholesterol Education Program Adult Treatment Panel III
NLP: natural language processing
LLM: large language model
LoRA: Low-Rank Adaptation
UPF: ultra-processed food
USDA: US Department of Agriculture

## References

1. Juul F, Parekh N, Martinez-Steele E, Monteiro CA, Chang VW. Ultra-processed food consumption among US adults from 2001 to 2018. Am J Clin Nutr 2022;115:211–21.

2. Monteiro CA, Cannon G, Levy RB, Moubarac J-C, Louzada ML, Rauber F, Khandpur N, Cediel G, Neri D, Martinez-Steele E, et al. Ultra-processed foods: what they are and how to identify them. Public Health Nutr 2019;22:936–41.

3. Monteiro CA, Louzada ML, Steele-Martinez E, Cannon G, Andrade GC, Baker P, Bes-Rastrollo M, Bonaccio M, Gearhardt AN, Khandpur N, et al. Ultra-processed foods and human health: the main thesis and the evidence. Lancet 2025;406:2667–84.

4. Lane MM, Gamage E, Du S, Ashtree DN, McGuinness AJ, Gauci S, Baker P, Lawrence M, Rebholz CM, Srour B, et al. Ultra-processed food exposure and adverse health outcomes: umbrella review of epidemiological meta-analyses. BMJ 2024;384:e077310.

5. Du S, Kim H, Crews DC, White K, Rebholz CM. Association Between Ultraprocessed Food Consumption and Risk of Incident CKD: A Prospective Cohort Study. Am J Kidney Dis 2022;80:589–598.e1.

6. Steele EM, O’Connor LE, Juul F, Khandpur N, Galastri Baraldi L, Monteiro CA, Parekh N, Herrick KA. Identifying and Estimating Ultraprocessed Food Intake in the US NHANES According to the Nova Classification System of Food Processing. J Nutr 2023;153:225–41.

7. Braesco V, Souchon I, Sauvant P, Haurogné T, Maillot M, Féart C, Darmon N. Ultra-processed foods: how functional is the NOVA system? Eur J Clin Nutr 2022;76:1245–53.

8. Vergeer L, Veira P, Bernstein JT, Weippert M, L’Abbé MR. The calorie and nutrient density of more-versus less-processed packaged food and beverage products in the Canadian Food Supply. Nutrients 2019;11:2782.

9. Brown TB, Mann B, Ryder N, Subbiah M, Kaplan J, Dhariwal P, Neelakantan A, Shyam P, Sastry G, Askell A, et al. Language Models are Few-Shot Learners [Internet]. arXiv; 2020 [cited 2026 July 30]. Available from: http://arxiv.org/abs/2005.14165

10. Grattafiori A, Dubey A, Jauhri A, Pandey A, Kadian A, Al-Dahle A, Letman A, Mathur A, Schelten A, Vaughan A, et al. The Llama 3 Herd of Models. arXiv. 2407.21783. Preprint; 2024.

11. arXiv R by. The Llama 4 Herd: Architecture, Training, Evaluation, and Deployment Notes [Internet]. arXiv:2601.11659. Preprint; 2026 [cited 2026 July 4]. Available from: http://arxiv.org/abs/2601.11659

12. Thinking Machines Lab, Lu K. GLM-5: from Vibe Coding to Agentic Engineering [Internet]. arXiv. 2602.15763v2. Preprint; 2025 [cited 2026 July 4]. Available from: https://thinkingmachines.ai/blog/on-policy-distillation/

13. Yang A, Li A, Yang B, Zhang B, Hui B, Zheng B, Yu B, Gao C, Huang C, Lv C, et al. Qwen3 Technical Report [Internet]. arXiv; 2025 [cited 2026 July 4]. Available from: http://arxiv.org/abs/2505.09388

14. Menichetti G, Ravandi B, Mozaffarian D, Barabási A-L. Machine learning prediction of the degree of food processing. Nat Commun 2023;14:2312.

15. Hu G, Flexner N, Tiscornia MV, L’Abbé MR. Accelerating the Classification of NOVA Food Processing Levels Using a Fine-Tuned Language Model: A Multi-Country Study. Nutrients 2023;15:4167.

16. Cattem MV de O, Machado FO, da Silva MEG, Canella DS, Koury JC. Comparing ChatGPT and DeepSeek for ultra-processed food classification: AI models for nutritional research and dietary assessment. Nutrition 2026;144:113066.

17. Martínez Steele E, Baraldi LG, Louzada ML da C, Moubarac J-C, Mozaffarian D, Monteiro CA. Ultra-processed foods and added sugars in the US diet: evidence from a nationally representative cross-sectional study. BMJ Open 2016;6:e009892.

18. Kim H, Hu EA, Rebholz CM. Ultra-processed food intake and mortality in the USA: results from the Third National Health and Nutrition Examination Survey (NHANES III, 1988–1994). Public Health Nutrition 2019;22:1777–85.

19. Feinberg A, Rebholz CM, Lemaitre RN, Fretts AM, Wiggins K, Sotoodehnia N, Psaty BM, Kim H. Associations between ultra-processed foods, plant and animal source, and mortality in older adults in the United States: results from the Cardiovascular Health Study. Am J Clin Nutr 2025;2:523–34.

20. Du S, Kim H, Rebholz CM. Higher Ultra-Processed Food Consumption Is Associated with Increased Risk of Incident Coronary Artery Disease in the Atherosclerosis Risk in Communities Study. J Nutr 2021;151:3746–54.

21. Ahluwalia N, Dwyer J, Terry A, Moshfegh A, Johnson C. Update on NHANES Dietary Data: Focus on Collection, Release, Analytical Considerations, and Uses to Inform Public Policy. Adv Nutr 2016;7:121–34.

22. Akinbami LJ, Chen T-C, Davy O, Ogden CL, Fink S, Clark J, Riddles MK, Mohadjer LK. National Health and Nutrition Examination Survey, 2017-March 2020 Prepandemic File: Sample Design, Estimation, and Analytic Guidelines. Vital Health Stat 1 2022;1–36.

23. Terry A, Chiappa M, McAllister J, Woodwell D, Graber J. Plan and Operations of the National Health and Nutrition Examination Survey, August 2021–August 2023. Hyattsville, MD: National Center for Health Statistics (U.S.); 2024 May.

24. Blanton CA, Moshfegh AJ, Baer DJ, Kretsch MJ. The USDA Automated Multiple-Pass Method Accurately Estimates Group Total Energy and Nutrient Intake. J Nutr 2006;136:2594–9.

25. Moshfegh AJ, Rhodes DG, Baer DJ, Murayi T, Clemens JC, Rumpler WV, Paul DR, Sebastian RS, Kuczynski KJ, Ingwersen LA, et al. The US Department of Agriculture Automated Multiple-Pass Method reduces bias in the collection of energy intakes. Am J Clin Nutr 2008;88:324–332 PMID: 18689367.

26. Buckley JP, Kim H, Wong E, Rebholz CM. Ultra-processed food consumption and exposure to phthalates and bisphenols in the US National Health and Nutrition Examination Survey, 2013–2014. Environ Int 2019;131:105057.

27. Kim H, Rebholz CM, Wong E, Buckley JP. Urinary organophosphate ester concentrations in relation to ultra-processed food consumption in the general US population. Environ Res 2019;109070.

28. Martínez Steele E, Popkin BM, Swinburn B, Monteiro CA. The share of ultra-processed foods and the overall nutritional quality of diets in the US: evidence from a nationally representative cross-sectional study. Popul Health Metr 2017;15:6.

29. U.S. Department of Agriculture. Food and Nutrient Database for Dietary Studies (FNDDS) [Internet]. Beltsville, MD: Agricultural Research Service; 2016 [cited 2019 Sept 18]. Available from: https://data.nal.usda.gov/dataset/food-and-nutrient-database-dietary-studies-fndds

30. Vaswani A, Shazeer N, Parmar N, Uszkoreit J, Jones L, Gomez AN, Kaiser L, Polosukhin I. Attention Is All You Need [Internet]. arXiv. 1706.03762. Preprint; 2017 [cited 2025 May 22]. Available from: arXiv:1706.03762

31. Gemma Team, Mesnard T, Hardin C, Dadashi R, Bhupatiraju S, Pathak S, Sifre L, Rivière M, Kale MS, Love J, et al. Gemma: Open Models Based on Gemini Research and Technology [Internet]. arXiv. 2403.08295. Preprint: arXiv; 2024 [cited 2025 May 22]. Available from: http://arxiv.org/abs/2403.08295

32. Gemma Team, Riviere M, Pathak S, Sessa PG, Hardin C, Bhupatiraju S, Hussenot L, Mesnard T, Shahriari B, Ramé A, et al. Gemma 2: Improving Open Language Models at a Practical Size [Internet]. arXiv. 2408.00118. Preprint: arXiv; 2024 [cited 2025 May 22]. Available from: http://arxiv.org/abs/2408.00118

33. Wolf T, Debut L, Sanh V, Chaumond J, Delangue C, Moi A, Cistac P, Rault T, Louf R, Funtowicz M, et al. HuggingFace’s Transformers: State-of-the-art Natural Language Processing [Internet]. arXiv. 1910.03771. Preprint; 2019 [cited 2025 May 22]. Available from: arXiv:1910.03771

34. Hu EJ, Shen Y, Wallis P, Allen-Zhu Z, Li Y, Wang S, Wang L, Chen W. LoRA: Low-Rank Adaptation of Large Language Models [Internet]. arXiv. 2106.09685. Preprint: arXiv; 2021 [cited 2025 May 22]. Available from: http://arxiv.org/abs/2106.09685

35. Du S, Chen J, Kim H, Lichtenstein AH, Yu B, Appel LJ, Coresh J, Rebholz CM. Protein Biomarkers of Ultra-Processed Food Consumption and Risk of Coronary Heart Disease, Chronic Kidney Disease, and All-Cause Mortality. J Nutr 2024;154:3235–45.

36. Hardy ST, Jaeger BC, Foti K, Ghazi L, Wozniak G, Muntner P. Trends in Blood Pressure Control among US Adults With Hypertension, 2013–2014 to 2021–2023. Am J Hypertens 2024;38:120–8.

37. Delgado C, Baweja M, Crews DC, Eneanya ND, Gadegbeku CA, Inker LA, Mendu ML, Miller WG, Moxey-Mims MM, Roberts GV, et al. A Unifying Approach for GFR Estimation: Recommendations of the NKF-ASN Task Force on Reassessing the Inclusion of Race in Diagnosing Kidney Disease. Am J Kidney Dis 2022;79:268–288.e1.

38. Kim H, Tang O, Rebholz CM, Grams ME, Coresh J, Christenson RH, Selvin E. Associations of glycated albumin and HbA1c with chronic kidney disease in US adults. J Appl Lab Med 2022;jfac006.

39. Alberti KGMM, Eckel RH, Grundy SM, Zimmet PZ, Cleeman JI, Donato KA, Fruchart J-C, James WPT, Loria CM, Smith SC, et al. Harmonizing the metabolic syndrome: a joint interim statement of the International Diabetes Federation Task Force on Epidemiology and Prevention; National Heart, Lung, and Blood Institute; American Heart Association; World Heart Federation; International Atherosclerosis Society; and International Association for the Study of Obesity. Circulation 2009;120:1640–5.

40. Lumley T. Analysis of Complex Survey Samples. Journal of Statistical Software 2004;9:1–19.

41. Buuren S van, Groothuis-Oudshoorn K. mice: Multivariate Imputation by Chained Equations in R. Journal of Statistical Software 2011;45:1–67.

42. Bonaccio M, Di Castelnuovo A, Costanzo S, De Curtis A, Persichillo M, Sofi F, Cerletti C, Donati MB, de Gaetano G, Iacoviello L. Ultra-processed food consumption is associated with increased risk of all-cause and cardiovascular mortality in the Moli-sani Study. Am J Clin Nutr 2021;113:446–455 PMID: 33333551.

43. Sullivan VK, Appel LJ, Anderson CAM, Kim H, Unruh ML, Lash JP, Trego M, Sondheimer J, Dobre M, Pradhan N, et al. Ultraprocessed Foods and Kidney Disease Progression, Mortality, and Cardiovascular Disease Risk in the CRIC Study. Am J Kidney Dis 2023;S0272–6386(23)00585-1.

44. Askari M, Heshmati J, Shahinfar H, Tripathi N, Daneshzad E. Ultra-processed food and the risk of overweight and obesity: a systematic review and meta-analysis of observational studies. Int J Obes (Lond) 2005; 2020;44:2080–91.

45. Hall KD, Ayuketah A, Brychta R, Cai H, Cassimatis T, Chen KY, Chung ST, Costa E, Courville A, Darcey V, et al. Ultra-processed diets cause excess calorie intake and weight gain: an inpatient randomized controlled trial of ad libitum food intake. Cell Metab 2019;30:67–77.e3.

46. Hamano S, Sawada M, Aihara M, Sakurai Y, Sekine R, Usami S, Kubota N, Yamauchi T. Ultra-processed foods cause weight gain and increased energy intake associated with reduced chewing frequency: A randomized, open-label, crossover study. Diabetes Obes Metab 2024;26:5431–43.

47. Hagerman CJ, Hong AE, Jennings E, Butryn ML. A Pilot Study of a Novel Dietary Intervention Targeting Ultra-Processed Food Intake. Obes Sci Pract 2024;10:e70029.

48. Maski MR, Scott TM, Chen Y, Zhou B, Naumova EN. Trends in chronic kidney disease and calories from ultra-processed foods: NHANES at the highly granular level. Discov Public Health 2025;22:169.

49. Kidney Disease: Improving Global Outcomes (KDIGO) CKD Work Group. KDIGO 2024 Clinical Practice Guideline for the Evaluation and Management of Chronic Kidney Disease. Kidney Int 2024;105:S117–314.

50. Vadiveloo MK, Gardner CD. Not All Ultra-Processed Foods Are Created Equal: A Case for Advancing Research and Policy That Balances Health and Nutrition Security. Diabetes Care 2023;46:1327–9.

51. Chen Z, Khandpur N, Desjardins C, Wang L, Monteiro CA, Rossato SL, Fung TT, Manson JE, Willett WC, Rimm EB, et al. Ultra-Processed Food Consumption and Risk of Type 2 Diabetes: Three Large Prospective U.S. Cohort Studies. Diabetes Care 2023;46:1335–44.

52. Fang Z, Rossato SL, Hang D, Khandpur N, Wang K, Lo C-H, Willett WC, Giovannucci EL, Song M. Association of ultra-processed food consumption with all cause and cause specific mortality: population based cohort study. BMJ 2024;385:e078476 PMID: 38719536 PMCID: PMC11077436.

53. Mendoza K, Smith-Warner SA, Rossato SL, Khandpur N, Manson JE, Qi L, Rimm EB, Mukamal KJ, Willett WC, Wang M, et al. Ultra-processed foods and cardiovascular disease: analysis of three large US prospective cohorts and a systematic review and meta-analysis of prospective cohort studies. Lancet Reg Health Am 2024;37:100859 PMID: 39286398 PMCID: PMC11403639.

54. Cordova R, Viallon V, Fontvieille E, Peruchet-Noray L, Jansana A, Wagner K-H, Kyrø C, Tjønneland A, Katzke V, Bajracharya R, et al. Consumption of ultra-processed foods and risk of multimorbidity of cancer and cardiometabolic diseases: a multinational cohort study. Lancet Reg Health Eur 2023;35:100771 PMID: 38115963 PMCID: PMC1073031.

55. Popkin BM. Global nutrition dynamics: the world is shifting rapidly toward a diet linked with noncommunicable diseases. Am J Clin Nutr 2006;84:289–98.

56. Heidemann C, Schulze MB, Franco OH, van Dam RM, Mantzoros CS, Hu FB. Dietary patterns and risk of mortality from cardiovascular disease, cancer, and all causes in a prospective cohort of women. Circulation 2008;118:230–7.

57. Martínez Steele E, Khandpur N, da Costa Louzada ML, Monteiro CA. Association between dietary contribution of ultra-processed foods and urinary concentrations of phthalates and bisphenol in a nationally representative sample of the US population aged 6 years and older. PLoS One 2020;15:e0236738.

58. Astrup A, Monteiro CA. Does the concept of “ultra-processed foods” help inform dietary guidelines, beyond conventional classification systems? NO. The American Journal of Clinical Nutrition 2022;116:1482–1488 PMID: 35670128.

59. Tucker KL. Is it time to take a closer look at ultraprocessed foods? The American Journal of Clinical Nutrition 2025;121:752–3.

60. Gibney MJ, Forde CG, Mullally D, Gibney ER. Ultra-processed foods in human health: a critical appraisal. Am J Clin Nutr 2017;106:717–24.

61. Eicher-Miller HA, Fulgoni VL, Keast DR. Contributions of processed foods to dietary intake in the US from 2003-2008: a report of the Food and Nutrition Science Solutions Joint Task Force of the Academy of Nutrition and Dietetics, American Society for Nutrition, Institute of Food Technologists, and International Food Information Council. J Nutr 2012;142:2065S–2072S.

62. Poti JM, Mendez MA, Ng SW, Popkin BM. Is the degree of food processing and convenience linked with the nutritional quality of foods purchased by US households?1234. Am J Clin Nutr 2015;101:1251–62.

63. Slimani N, Deharveng G, Southgate D a. T, Biessy C, Chajès V, van Bakel MME, Boutron-Ruault MC, McTaggart A, Grioni S, Verkaik-Kloosterman J, et al. Contribution of highly industrially processed foods to the nutrient intakes and patterns of middle-aged populations in the European Prospective Investigation into Cancer and Nutrition study. Eur J Clin Nutr 2009;63 Suppl 4:S206–225.

