## Supplemental Tables and Figures for "UPFinder-beta, a large language model to automatically classify food processing levels and identify ultra-processed foods in NHANES according to the Nova framework: a cross-sectional validation study"

Guanghao Qi, PhD
Department of Biostatistics
University of Washington
3980 15th Ave NE
Seattle, WA 98105
Phone: 206-685-7902
Email: gqi@uw.edu

Hyunju Kim, PhD, MPH
Department of Epidemiology
University of Washington
3980 15th Ave NE
Seattle, WA 98105
Phone: 206-685-7902
Email: hyunjuk1@uw.edu

### Supplemental Table 1. List of subgroups within ultra-processed foods (UPF)

| Subgroups within UPF | Examples of foods and ingredients |
| --- | --- |
| 1. Breads and tortillas | White bread, white with whole wheat swirl bread, Cuban bread, French or Vienna bread, pita bread, focaccia, soft white roll, white roll, hot dog bun. French or Vienna roll, ready-to-bake tortillas, bagels |
| 2. Soft and fruit drinks | Soft drink, cola, diet soft drink, cream soda, sweetened iced tea (ready to drink), fruit punch; nutritional shake; fruit nectar; coffee drinks |
| 3. Cakes, cookies, pies | Cookies, dry mix yellow cake, commercially prepared sponge cake, commercially prepared yellow cake, cake with vanilla frosting, cupcake, pound cake, chocolate cake, commercially prepared cake with chocolate frosting, oatmeal pie, pecan pie, fruit muffin, chocolate muffin, plain muffin, scones; pancakes; frostings; |
| 4. Salty snacks | Salty snacks (corn nuts, plain), mozzarella sticks, plantain chips (salted), salty tortilla chips, salty snack mixture, pita chips, popcorn, pretzels |
| 5. Frozen and shelf-stable plate meals | Meat loaf with potatoes (frozen meal), meat loaf dinner (frozen meal), Salisbury steak with gravy, mac and cheese (frozen meals), fried chicken (frozen meals); turkey with gravy (frozen meals), Swedish meatballs with noodles (diet frozen meals) |
| 6. Pizza (ready-to-eat/heat) | Meat pizza from a fast food restaurant, cheese pizza from a fast food restaurant, pizza with pepperoni |
| 7. Breakfast cereals | Ready-to-eat cereals; granola bars |
| 8. Sauces, dressings, and gravies | Cheese sauce, salad dressing (mayonnaise), salad dressing (Italian), chicken gravy (ready-to-eat), barbecue sauce, alfredo sauce, salsa (ready-to-serve) |
| 9. Reconstituted meat or fish products | Ground beef patty, beef bacon, frankfurter, pork and beef sausage, bologna, chorizo, pepperoni, chicken tenders, chicken patty, chicken nuggets, fish stick (patty or nugget) |
| 10. Ice cream and ice pops | Vanilla ice cream, chocolate ice cream; ice cream, bar or stick |
| 11. Sweet snacks | Sweet chocolate candies, semi-sweet chocolate candies, milk chocolate candies, frosted sweet rolls, butterscotch morsels; applesauce, sweetened |
| 12. Milk-based drinks | Canned evaporated milk, chocolate milk, strawberry milk, malted milk |
| 13. Milk-based desserts | Ready-to-eat and dry-mix desserts such as pudding, tiramisu, chocolate mousse |
| 14. French fries and other potato products | Potato chips, potato sticks, French fried potatoes, French fries with cheese and bacon, French fries with cheese (fast food), white potato puffs, ready-to-eat mashed potatoes (from dry mix) |
| 15. Sandwiches and hamburgers on bun (ready-to-eat/heat) | Grilled cheese from a fast food restaurant, cheeseburgers, double cheeseburgers, bacon, chicken, and tomato club sandwiches, chicken fillet sandwiches from a fast food restaurant, chicken patty sandwich (fast foods) |

| | |
| --- | --- |
| 16. Instant and canned soups | Instant noodle soup, ramen noodle soup, canned beef noodle soup, chicken broth soup, chicken noodle soup, canned chunky beef soup (ready-to-serve), wonton soup (Chinese restaurant) |
| 17. Other ultra-processed foods | Soy products (e.g., sweetened soy milk). infant formula, dips, spreads, mustard and catsup, margarine, sugar substitutes, sweeteners and all syrups (excluding 100% maple syrup), distilled alcoholic drinks, cream substitutes, cheese spread |
| 18. Yogurt | Flavored nonfat yogurt (vanilla, chocolate, fruit flavored), flavored Greek yogurt (vanilla, chocolate, fruit flavored), frozen yogurts |

Adapted from Buckley JP, Kim H, Wong E, Rebholz CM. Ultra-processed food consumption and exposure to phthalates and bisphenols in the US National Health and Nutrition Examination Survey, 2013–2014. Environ Int 2019;131:105057.

**Supplemental Table 2.** Multicollinearity among exposure and covariates quantified by the generalized variance inflation factor (GVIF).

| Variable | GVIF |
| --- | --- |
| UPF consumption | 1.10 |
| Age | 1.16 |
| Sex | 1.15 |
| Race | 1.29 |
| Total energy intake | 1.15 |
| Education | 1.48 |
| Poverty income ratio $< 1.3$ | 1.55 |
| $1.3 \leq$ Poverty income ratio $< 3.5$ | 1.35 |
| Smoking | 1.21 |
| Days of physical activity in a week | 1.01 |
| Study cycle | 1.06 |

UPF consumption is defined as the proportion of calorie intake from foods classified as Nova 4, a continuous variable

**Supplemental Table 3.** Evaluation of linearity assumption and influential observations in association analysis.

| Outcome | Effect size measure | UPF quadratic term coefficient and CI | P-value | Max dfbeta | N |
| --- | --- | --- | --- | --- | --- |
| BMI | Mean difference | 0.005 (-0.022, 0.032) | 0.743 | 0.19 | 17624 |
| Systolic BP | Mean difference | -0.031 (-0.092, 0.031) | 0.335 | 0.27 | 17041 |
| Diastolic BP | Mean difference | -0.034 (-0.076, 0.008) | 0.116 | 0.20 | 17017 |
| eGFR | Mean difference | 0.022 (-0.028, 0.072) | 0.399 | 0.23 | 16668 |
| Urine albumin-to-creatinine ratio (uACR) | Mean difference | 0.112 (-0.456, 0.679) | 0.701 | 0.31 | 17393 |
| Fasting glucose | Mean difference | -0.024 (-0.169, 0.121) | 0.746 | 0.74 | 8371 |
| Triglycerides | Mean difference | -0.187 (-0.638, 0.264) | 0.42 | 0.39 | 8128 |
| HDL cholesterol | Mean difference | 0.002 (-0.076, 0.081) | 0.952 | 0.63 | 16732 |
| Waist circumference | Mean difference | 0.004 (-0.063, 0.071) | 0.908 | 0.23 | 17186 |
| Metabolic syndrome | OR | 0.992 (0.980, 1.005) | 0.229 | 0.18 | 7720 |
| Obesity (BMI>=30) | OR | 0.999 (0.990, 1.008) | 0.811 | 0.19 | 17624 |
| Hypertension | OR | 1.001 (0.993, 1.009) | 0.788 | 0.22 | 17624 |
| Chronic kidney disease | OR | 1.002 (0.992, 1.012) | 0.687 | 0.22 | 17624 |
| Diabetes | OR | 0.994 (0.984, 1.004) | 0.229 | 0.29 | 17624 |

We refit the model using 4 cycles with UPF consumption and its quadratic terms as exposures, i.e., outcome ~ UPF + $UPF^2$ + covariates. Influence of an observation is quantified by dfbeta, and the maximum across all observations is reported below.

**Supplementary Table 4.** Nutritional characteristics of diets according to quartiles of UPF intake (determined manually and by UPFinder) for NHANES 2013-2023 cycles

| Characteristic | Quartile 1 | Quartile 2 | Quartile 3 | Quartile 4 |
| --- | --- | --- | --- | --- |
| N (unweighted) | 7,640 | 7,637 | 7,636 | 7,636 |
| Energy (kcal/day) | 1946 (20) | 2083 (17) | 2128 (17) | 2117 (14) |
| Carbohydrate, % energy | 45.4 (0.3) | 47.4 (0.2) | 49.0 (0.2) | 49.1 (0.2) |
| Protein, % energy | 17.9 (0.1) | 15.9 (0.1) | 14.4 (0.1) | 13.3 (0.1) |
| Total fat, % energy | 35.3 (0.2) | 35.5 (0.2) | 35.6 (0.2) | 36.6 (0.2) |
| Saturated fat, % energy | 11.3 (0.1) | 11.7 (0.1) | 11.9 (0.1) | 12.1 (0.1) |
| Monounsaturated fat, % energy | 12.5 (0.1) | 12.1 (0.1) | 11.9 (0.1) | 12.2 (0.1) |
| Polyunsaturated fat, % energy | 8.0 (0.1) | 8.1 (0.1) | 8.3 (0.1) | 8.7 (0.1) |
| Cholesterol (mg/1000 kcal) | 177 (4) | 151 (2) | 131 (2) | 110 (2) |
| Dietary fiber (g/1000 kcal) | 10.0 (0.1) | 8.5 (0.1) | 7.5 (0.1) | 6.3 (0.1) |
| Sodium (mg/1000 kcal) | 1681 (11) | 1635 (10) | 1626 (8) | 1677 (36) |
| Potassium (mg/1000 kcal) | 1524 (10) | 1311 (9) | 1150 (7) | 1009 (7) |
| Calcium (mg/1000 kcal) | 506 (6) | 496 (5) | 477 (4) | 447 (8) |
| Phosphorus (mg/1000 kcal) | 730 (4) | 681 (4) | 637 (4) | 588 (4) |
| Magnesium (mg/1000 kcal) | 177 (1) | 152 (1) | 134 (1) | 117 (2) |
| Iron (mg/1000 kcal) | 7.2 (0.0) | 7.0 (0.1) | 6.8 (0.1) | 6.2 (0.1) |
| Zinc (mg/1000 kcal) | 5.9 (0.0) | 5.3 (0.0) | 5.0 (0.0) | 4.5 (0.0) |
| Vitamin A, RAE (mcg/1000 kcal) | 393 (7) | 335 (5) | 286 (4) | 226 (4) |
| Vitamin B1/thiamin (mg/1000 kcal) | 0.79 (0.01) | 0.80 (0.01) | 0.77 (0.01) | 0.73 (0.01) |
| Vitamin B2/riboflavin (mg/1000 kcal) | 1.09 (0.01) | 1.06 (0.01) | 1.00 (0.01) | 0.91 (0.01) |
| Niacin (mg/1000 kcal) | 12.9 (0.1) | 12.5 (0.1) | 11.8 (0.1) | 11.7 (0.2) |
| Vitamin B6 (mg/1000 kcal) | 1.15 (0.01) | 1.06 (0.02) | 0.96 (0.02) | 0.84 (0.02) |
| Vitamin B12 (mcg/1000 kcal) | 2.49 (0.04) | 2.37 (0.04) | 2.26 (0.04) | 2.10 (0.05) |
| Vitamin C (mg/1000 kcal) | 53.4 (1.0) | 43.7 (1.0) | 36.2 (0.7) | 27.6 (0.8) |
| Vitamin E, alpha-tocopherol (mg/1000 kcal) | 4.9 (0.1) | 4.5 (0.0) | 4.2 (0.1) | 4.0 (0.1) |
| Folate, food (mcg/1000 kcal) | 131.9 (1.6) | 105.3 (1.2) | 89.3 (0.8) | 78.3 (0.7) |
| Folic acid (mcg/1000 kcal) | 74.0 (1.3) | 86.0 (1.5) | 90.1 (1.7) | 83.1 (1.7) |

Macronutrients are expressed in as a percent of total energy intake. Fiber, cholesterol, and micronutrients are expressed as per 1,000 kcal. Values are mean (standard deviation).

**Supplementary Table 5.** Associations between UPF intake (as a continuous variable) and prevalent cardiometabolic conditions and biomarkers

| Outcome | Effect size measure | Effect size and 95% CI (per +10% total energy intake from UPF) | P-value | N |
|---|---|---|---|---|
| 4 pooled cycles (2013-2014, 2015-2016, 2017-March 2020, 2021-2023) | | | | |
| BMI | Mean difference | 0.248 (0.185, 0.311) | <0.001 | 17624 |
| Systolic BP | Mean difference | 0.133 (0.002, 0.264) | 0.052 | 17041 |
| Diastolic BP | Mean difference | 0.171 (0.058, 0.283) | 0.005 | 17017 |
| eGFR | Mean difference | -0.083 (-0.245, 0.079) | 0.321 | 16668 |
| Urine albumin-to-creatinine ratio (uACR) | Mean difference | 0.140 (-1.443, 1.723) | 0.863 | 17393 |
| Fasting glucose | Mean difference | 0.536 (0.121, 0.952) | 0.015 | 8371 |
| Triglycerides | Mean difference | 0.521 (-1.436, 2.479) | 0.604 | 8128 |
| HDL cholesterol | Mean difference | -0.498 (-0.663, -0.332) | <0.001 | 16732 |
| Waist circumference | Mean difference | 0.665 (0.507, 0.822) | <0.001 | 17186 |
| Metabolic syndrome[1] | OR | 1.075 (1.037, 1.114) | <0.001 | 7720 |
| Obesity (BMI>=30) | OR | 1.084 (1.061, 1.107) | <0.001 | 17624 |
| Hypertension | OR | 1.060 (1.037, 1.085) | <0.001 | 17624 |
| Chronic kidney disease | OR | 1.031 (1.000, 1.064) | 0.057 | 17624 |
| Diabetes | OR | 1.052 (1.016, 1.090) | 0.006 | 17624 |
| 2 cycles (2013-2014, 2021-2023) | | | | |
| BMI | Mean difference | 0.256 (0.161, 0.351) | <0.001 | 6488 |
| Systolic BP | Mean difference | 0.021 (-0.174, 0.215) | 0.838 | 6356 |
| Diastolic BP | Mean difference | 0.154 (-0.009, 0.317) | 0.089 | 6342 |
| eGFR | Mean difference | -0.170 (-0.436, 0.097) | 0.236 | 6166 |
| Urine albumin-to-creatinine ratio (uACR) | Mean difference | 0.243 (-1.859, 2.345) | 0.825 | 6413 |
| Fasting glucose | Mean difference | 0.805 (0.243, 1.367) | 0.016 | 3166 |
| Triglycerides | Mean difference | 1.962 (-0.236, 4.160) | 0.106 | 3115 |
| HDL cholesterol | Mean difference | -0.559 (-0.731, -0.386) | <0.001 | 6190 |
| Waist circumference | Mean difference | 0.661 (0.427, 0.895) | <0.001 | 6335 |
| Metabolic syndrome[1] | OR | 1.088 (1.031, 1.148) | 0.01 | 3003 |
| Obesity (BMI>=30) | OR | 1.084 (1.047, 1.122) | <0.001 | 6488 |
| Hypertension | OR | 1.062 (1.018, 1.107) | 0.016 | 6488 |
| Chronic kidney disease | OR | 1.061 (0.993, 1.134) | 0.104 | 6488 |
| Diabetes | OR | 1.078 (1.022, 1.137) | 0.017 | 6488 |

[1] Having at least three of the following conditions: 1) hyperglycemia (fasting glucose $\geq$ 100 mg/dL or current use of medication for diabetes), (2) hypertriglyceridemia (triglycerides $\geq$ 150 mg/dL or current use of medication for dyslipidemia), (3) low high-density lipoprotein (HDL)-cholesterol (C) (<40 mg/dL in male or <50 mg/dL in female), (4) elevated blood pressure (systolic $\geq$ 130 mmHg, diastolic $\geq$ 85 mmHg, or current use of medication for hypertension), and (5) abdominal obesity (waist circumference > 102 cm in males or > 88 cm in females).

See **Figure 4** for significant results at FDR<0.05.
OR: Odds ratio. CI: Confidence interval. N: Number of subjects used in the regression

**Supplementary Table 6.** Associations between quartiles of UPF (Q4 vs Q1) and prevalent cardiometabolic conditions and biomarkers

| Outcome | Effect size measure | Effect size and 95% CI (Q4 vs Q1) | P-value | N |
| --- | --- | --- | --- | --- |
| 4 pooled cycles (2013-2014, 2015-2016, 2017-March 2020, 2021-2023) | | | | |
| BMI | Mean difference | 1.294 (0.855, 1.732) | <0.001 | 17624 |
| Systolic BP | Mean difference | 0.397 (-0.557, 1.350) | 0.419 | 17041 |
| Diastolic BP | Mean difference | 0.711 (-0.074, 1.495) | 0.082 | 17017 |
| eGFR | Mean difference | -0.202 (-1.300, 0.896) | 0.72 | 16668 |
| Urine albumin-to-creatinine ratio (uACR) | Mean difference | 2.301 (-9.120, 13.721) | 0.695 | 17393 |
| Fasting glucose | Mean difference | 2.560 (-0.399, 5.519) | 0.096 | 8371 |
| Triglycerides | Mean difference | 1.703 (-9.997, 13.402) | 0.777 | 8128 |
| HDL cholesterol | Mean difference | -2.972 (-3.925, -2.020) | <0.001 | 16732 |
| Waist circumference | Mean difference | 3.689 (2.651, 4.726) | <0.001 | 17186 |
| Metabolic syndrome[1] | OR | 1.396 (1.121, 1.739) | 0.005 | 7720 |
| Obesity (BMI>=30) | OR | 1.506 (1.294, 1.752) | <0.001 | 17624 |
| Hypertension | OR | 1.404 (1.215, 1.622) | <0.001 | 17624 |
| Chronic kidney disease | OR | 1.161 (0.961, 1.401) | 0.128 | 17624 |
| Diabetes | OR | 1.367 (1.059, 1.764) | 0.02 | 17624 |
| 2 cycles (2013-2014, 2021-2023) | | | | |
| BMI | Mean difference | 1.516 (0.801, 2.232) | 0.002 | 6488 |
| Systolic BP | Mean difference | -0.043 (-1.503, 1.418) | 0.956 | 6356 |
| Diastolic BP | Mean difference | 0.494 (-0.537, 1.526) | 0.37 | 6342 |
| eGFR | Mean difference | -0.850 (-2.488, 0.788) | 0.333 | 6166 |
| Urine albumin-to-creatinine ratio (uACR) | Mean difference | 7.474 (-9.987, 24.934) | 0.421 | 6413 |
| Fasting glucose | Mean difference | 3.948 (-0.685, 8.581) | 0.126 | 3166 |
| Triglycerides | Mean difference | 5.348 (-9.283, 19.978) | 0.49 | 3115 |
| HDL cholesterol | Mean difference | -3.447 (-4.704, -2.191) | <0.001 | 6190 |
| Waist circumference | Mean difference | 3.940 (2.258, 5.622) | <0.001 | 6335 |
| Metabolic syndrome[1] | OR | 1.487 (1.067, 2.072) | 0.041 | 3003 |
| Obesity (BMI>=30) | OR | 1.637 (1.288, 2.081) | 0.002 | 6488 |
| Hypertension | OR | 1.370 (1.047, 1.794) | 0.045 | 6488 |
| Chronic kidney disease | OR | 1.308 (0.900, 1.901) | 0.19 | 6488 |
| Diabetes | OR | 1.410 (0.923, 2.154) | 0.143 | 6488 |

[1] Having at least three of the following conditions: 1) hyperglycemia (fasting glucose $\geq$ 100 mg/dL or current use of medication for diabetes), (2) hypertriglyceridemia (triglycerides $\geq$ 150 mg/dL or current use of medication for dyslipidemia), (3) low high-density lipoprotein (HDL)-cholesterol (C) (<40 mg/dL in male or <50 mg/dL in female), (4) elevated blood pressure (systolic $\geq$ 130 mmHg, diastolic $\geq$ 85 mmHg, or current use of medication for hypertension), and (5) abdominal obesity (waist circumference > 102 cm in males or > 88 cm in females).

See **Supplemental Figure 2** for significant results at FDR<0.05. Effect size is represented as mean difference between Q1 and Q4 for continuous biomarkers and odds ratio (OR) for binary conditions

OR: Odds ratio. CI: Confidence interval. N: Number of subjects used in the regression

**Supplemental Table 7.** Proportion of missing data for variables used in the association analysis

| Variable | Role in the association analysis | Proportion of missing data |
| --- | --- | --- |
| Age | Covariate | 0 |
| Sex | Covariate | 0 |
| Race | Covariate | 0 |
| Total energy intake | Covariate | 0 |
| Education | Covariate | 0.35 |
| Poverty income ratio $< 1.3$ | Covariate | 0 |
| $1.3 \leq$ Poverty income ratio $< 3.5$ | Covariate | 0 |
| Smoking | Covariate | 0.31 |
| Days of physical activity in a week | Covariate | 0.34 |
| BMI | Covariate | 0 |
| Systolic BP | Outcome | 0.15 |
| Diastolic BP | Outcome | 0.15 |
| eGFR | Outcome | 0.38 |
| Urine albumin-to-creatinine ratio (uACR) | Outcome | 0.06 |
| Fasting glucose | Outcome | 0.62 |
| Triglycerides | Outcome | 0.64 |
| HDL cholesterol | Outcome | 0.16 |
| Waist circumference | Outcome | 0.03 |
| Metabolic syndrome | Outcome | 0.65 |
| Obesity (BMI>=30) | Outcome | 0 |
| Hypertension | Outcome | 0 |
| Chronic kidney disease | Outcome | 0 |
| Diabetes | Outcome | 0 |
| Proportion of calorie intake from foods classified as Nova 4 | Exposure | 0 |

**Supplementary Table 8.** Associations between UPF intake (as a continuous variable) and prevalent cardiometabolic conditions and biomarkers estimated using multiple imputation

| Outcome | Effect size measure | Effect size and 95% CI (per +10% total energy intake from UPF) | P-value | N |
| --- | --- | --- | --- | --- |
| Imputing covariates only | | | | |
| BMI | Mean difference | 0.254 (0.196, 0.313) | <0.001 | 19998 |
| Systolic BP | Mean difference | 0.142 (0.022, 0.263) | 0.022 | 19360 |
| Diastolic BP | Mean difference | 0.161 (0.049, 0.273) | 0.006 | 19335 |
| eGFR | Mean difference | -0.138 (-0.301, 0.026) | 0.097 | 18807 |
| Urine albumin-to-creatinine ratio (uACR) | Mean difference | 0.170 (-1.304, 1.644) | 0.817 | 19720 |
| Fasting glucose | Mean difference | 0.621 (0.246, 0.995) | 0.002 | 9648 |
| Triglycerides | Mean difference | 0.644 (-1.182, 2.470) | 0.482 | 9350 |
| HDL cholesterol | Mean difference | -0.460 (-0.614, -0.307) | <0.001 | 18898 |
| Waist circumference | Mean difference | 0.654 (0.507, 0.801) | <0.001 | 19477 |
| Metabolic syndrome[1] | OR | 1.077 (1.040, 1.114) | <0.001 | 8881 |
| Obesity (BMI>=30) | OR | 1.080 (1.058, 1.102) | <0.001 | 19998 |
| Hypertension | OR | 1.059 (1.036, 1.082) | <0.001 | 19998 |
| Chronic kidney disease | OR | 1.031 (1.002, 1.060) | 0.034 | 19998 |
| Diabetes | OR | 1.057 (1.025, 1.091) | <0.001 | 19998 |
| Imputing outcomes and covariates | | | | |
| BMI | Mean difference | 0.254 (0.196, 0.313) | <0.001 | 19998 |
| Systolic BP | Mean difference | 0.133 (0.011, 0.254) | 0.033 | 19998 |
| Diastolic BP | Mean difference | 0.154 (0.042, 0.266) | 0.008 | 19998 |
| eGFR | Mean difference | -0.144 (-0.305, 0.017) | 0.078 | 19998 |
| Urine albumin-to-creatinine ratio (uACR) | Mean difference | 0.248 (-1.226, 1.722) | 0.736 | 19998 |
| Fasting glucose | Mean difference | 0.541 (0.202, 0.879) | 0.003 | 19998 |
| Triglycerides | Mean difference | 0.566 (-0.832, 1.964) | 0.413 | 19998 |
| HDL cholesterol | Mean difference | -0.476 (-0.629, -0.323) | <0.001 | 19998 |
| Waist circumference | Mean difference | 0.664 (0.516, 0.812) | <0.001 | 19998 |
| Metabolic syndrome[1] | OR | 1.075 (1.045, 1.106) | <0.001 | 19998 |
| Obesity (BMI>=30) | OR | 1.080 (1.058, 1.102) | <0.001 | 19998 |
| Hypertension | OR | 1.059 (1.036, 1.082) | <0.001 | 19998 |
| Chronic kidney disease | OR | 1.031 (1.003, 1.060) | 0.033 | 19998 |
| Diabetes | OR | 1.058 (1.025, 1.091) | <0.001 | 19998 |

[1] Having at least three of the following conditions: 1) hyperglycemia (fasting glucose ≥ 100 mg/dL or current use of medication for diabetes), (2) hypertriglyceridemia (triglycerides ≥ 150 mg/dL or current use of medication for dyslipidemia), (3) low high-density lipoprotein (HDL)-cholesterol (C) (<40 mg/dL in male or <50 mg/dL in female), (4) elevated blood pressure (systolic ≥ 130 mmHg, diastolic ≥ 85 mmHg, or current use of medication for hypertension), and (5) abdominal obesity (waist circumference > 102 cm in males or > 88 cm in females).

**Supplemental Table 9.** Associations between 10-percentage-point-increase in the proportion of total energy intake from UPF and prevalent conditions in 2013-2014 and 2021-2023, together and separately

| | OR (95% CI) per +10% total energy intake from UPF | | |
| --- | --- | --- | --- |
| | 2013-2014 and 2021-2023 | 2013-2014 only | 2021-2023 only |
| Metabolic syndrome[1] | 1.088 (1.031, 1.148) | 1.039 (0.961, 1.124) | 1.189 (1.119, 1.265) |
| Obesity (BMI>=30) | 1.083 (1.047, 1.121) | 1.081 (1.033, 1.132) | 1.079 (1.022, 1.138) |
| Hypertension | 1.062 (1.017, 1.111) | 1.044 (0.989, 1.104) | 1.089 (1.102, 1.161) |
| Chronic kidney disease | 1.061 (0.99, 1.333) | 1.064 (0.989, 1.149) | 1.047 (0.931, 1.178) |
| Diabetes | 1.078 (1.022, 1.137) | 1.062 (0.989, 1.139) | 1.109 (1.043, 1.179) |

[1] Having at least three of the following conditions: 1) hyperglycemia (fasting glucose ≥ 100 mg/dL or current use of medication for diabetes), (2) hypertriglyceridemia (triglycerides ≥ 150 mg/dL or current use of medication for dyslipidemia), (3) low high-density lipoprotein (HDL)-cholesterol (C) (<40 mg/dL in male or <50 mg/dL in female), (4) elevated blood pressure (systolic ≥ 130 mmHg, diastolic ≥ 85 mmHg, or current use of medication for hypertension), and (5) abdominal obesity (waist circumference > 102 cm in males or > 88 cm in females).

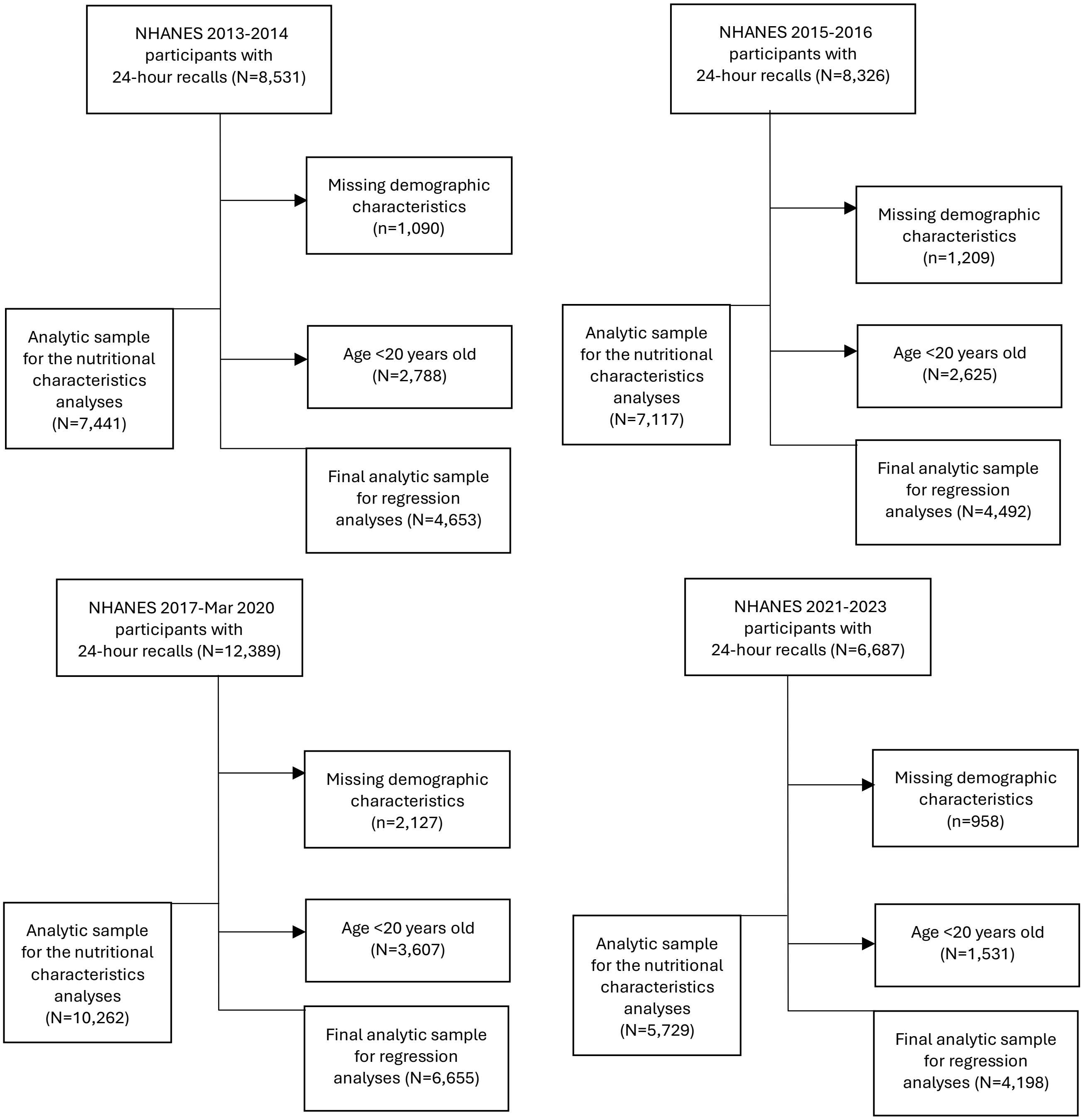


**Supplemental Figure 1.** Flow diagram of study participants

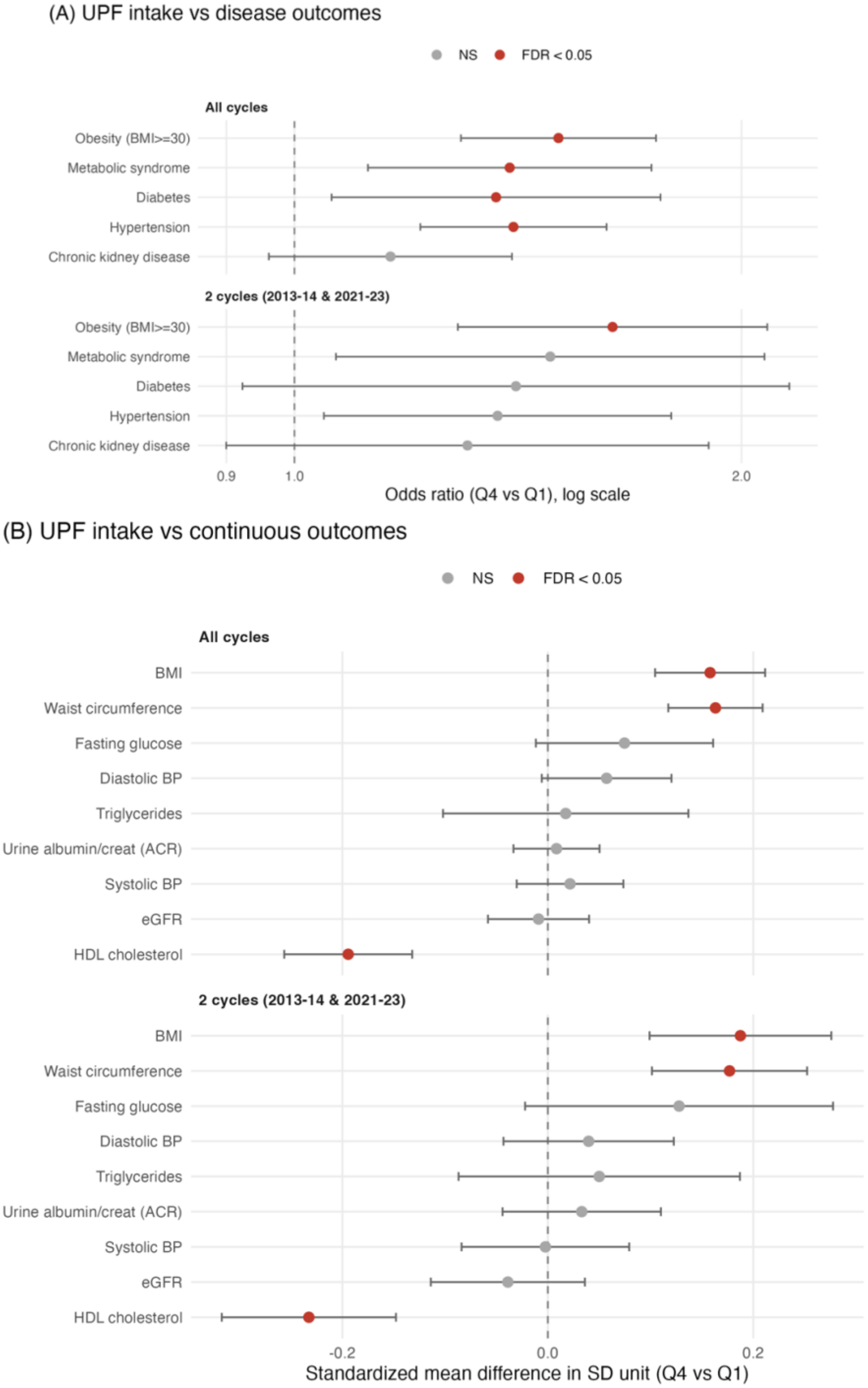


**Supplementary Figure 2**. **Associations between quartiles of UPF and (A) prevalent cardiometabolic conditions, and (B) biomarkers that constitute these conditions.** X-axis represents log odds ratio in panel A or mean difference in SD unit in panel B. Points indicate estimates and horizontal line segments represent 95% confidence intervals. We conducted analyses in all four cycles (NHANES 2013-2014, 2015-2016, 2017-March 2020, 2021-2023) in which Nova categories were determined manually and by large language model (UPFinder) and then cycles (2013-2014, 2021-2023) in which Nova categories were determined manually. We used logistic regression models for binary outcomes and linear regression models for continuous outcomes, adjusting for age, sex, race/ethnicity, total energy intake, education, income, smoking status, physical activity, and study cycle. To account for multiple testing, we used the false discovery rate $<0.05$. Analyses included adults only ($\geq 20$ years). See Supplementary Table 4 for full results.

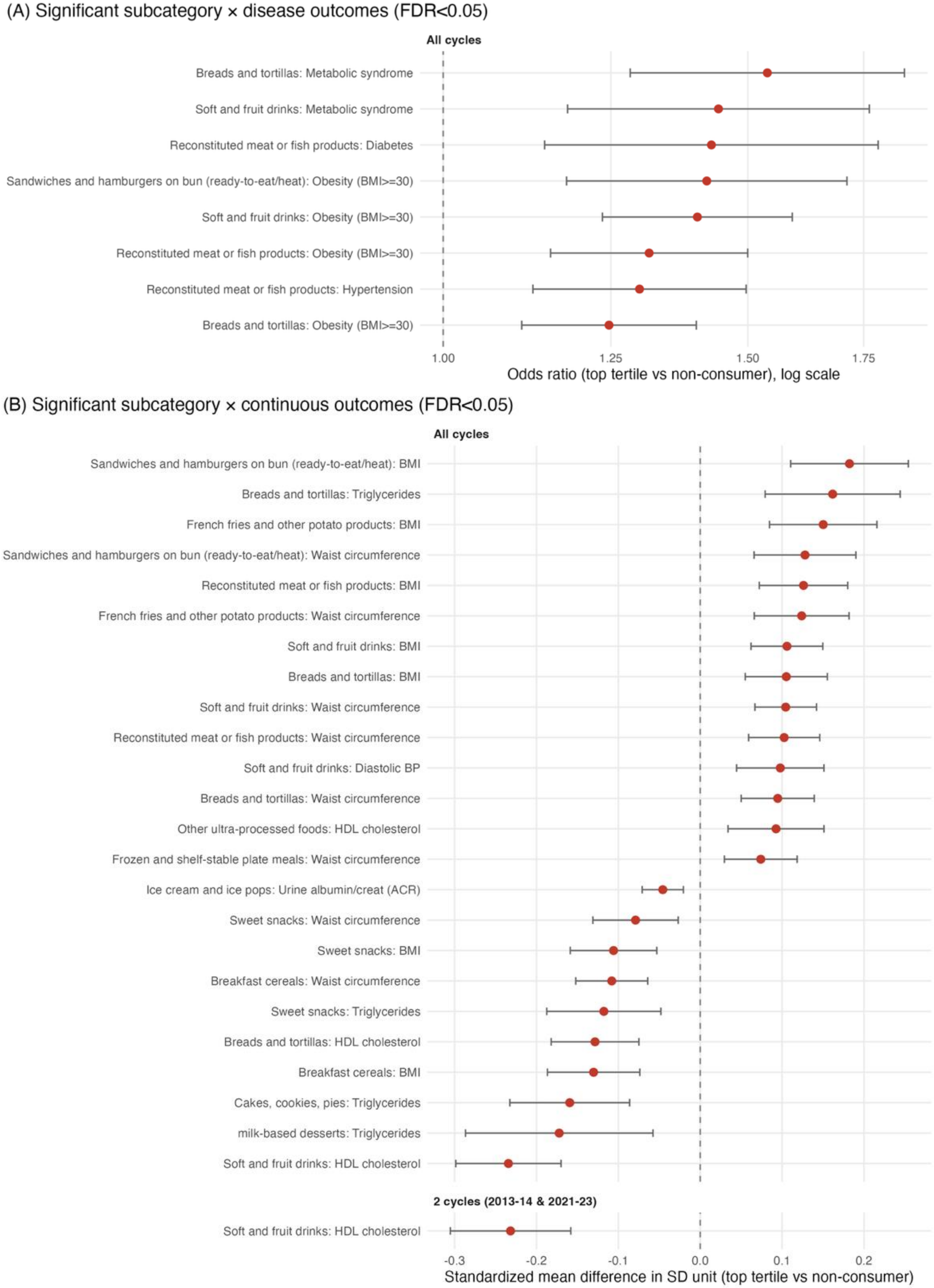
(A) Significant subcategory × disease outcomes (FDR<0.05)
All cycles
Breads and tortillas: Metabolic syndrome
Soft and fruit drinks: Metabolic syndrome
Reconstituted meat or fish products: Diabetes
Sandwiches and hamburgers on bun (ready-to-eat/heat): Obesity (BMI>=30)
Soft and fruit drinks: Obesity (BMI>=30)
Reconstituted meat or fish products: Obesity (BMI>=30)
Reconstituted meat or fish products: Hypertension
Breads and tortillas: Obesity (BMI>=30)
1.00
1.25
1.50
1.75
Odds ratio (top tertile vs non-consumer), log scale
(B) Significant subcategory × continuous outcomes (FDR<0.05)
All cycles
Sandwiches and hamburgers on bun (ready-to-eat/heat): BMI
Breads and tortillas: Triglycerides
French fries and other potato products: BMI
Sandwiches and hamburgers on bun (ready-to-eat/heat): Waist circumference
Reconstituted meat or fish products: BMI
French fries and other potato products: Waist circumference
Soft and fruit drinks: BMI
Breads and tortillas: BMI
Soft and fruit drinks: Waist circumference
Reconstituted meat or fish products: Waist circumference
Soft and fruit drinks: Diastolic BP
Breads and tortillas: Waist circumference
Other ultra-processed foods: HDL cholesterol
Frozen and shelf-stable plate meals: Waist circumference
Ice cream and ice pops: Urine albumin/creat (ACR)
Sweet snacks: Waist circumference
Sweet snacks: BMI
Breakfast cereals: Waist circumference
Sweet snacks: Triglycerides
Breads and tortillas: HDL cholesterol
Breakfast cereals: BMI
Cakes, cookies, pies: Triglycerides
milk-based desserts: Triglycerides
Soft and fruit drinks: HDL cholesterol
2 cycles (2013-14 & 2021-23)
Soft and fruit drinks: HDL cholesterol
-0.3
-0.2
-0.1
0.0
0.1
0.2
Standardized mean difference in SD unit (top tertile vs non-consumer)

**Supplementary Figure 3**. **Association between top tertile vs non-consumer of UPF subgroup intake (A) prevalent cardiometabolic conditions, and (B) biomarkers of these conditions.** X-axis represents log odds ratio in panel A or mean difference in SD unit in panel B. Points indicate estimates and horizontal line segments represent 95% confidence intervals. We conducted analyses in all four cycles (NHANES 2013-2014, 2015-2016, 2017-March 2020, 2021-2023) in which Nova categories were determined manually and by large language model (UPFinder) and then cycles (2013-2014, 2021-2023) in which Nova categories were determined manually. We used logistic regression models for binary outcomes and linear regression models for continuous outcomes, adjusting for age, sex, race/ethnicity, total energy intake, education, income, smoking status, physical activity, and study cycle. To account for multiple testing, we used the false discovery rate $<0.05$. Analyses included adults only ($\geq 20$ years).
